# Normative Multi-Featural Profiling of Time Series in Focal Epilepsy

**DOI:** 10.64898/2026.12.08.26369910

**Authors:** Hamid Karimi-Rouzbahani, Aileen McGonigal

## Abstract

Precise localisation of the seizure onset zone (SOZ) and accurate prediction of post-surgical outcomes remain major challenges in drug-resistant focal epilepsy. Conventional quantitative intracranial EEG (iEEG) analyses rely primarily on linear spectral power and coherence mapped against normative atlases, inherently overlooking non-linear dynamics and micro-transient non-stationarities. In addition, abundant inter-ictal data may carry rich information on epileptogenic networks, yet relatively under-utilised relative to ictal data. We evaluated whether high-dimensional normative time-series profiling of interictal iEEG improves SOZ localisation and post-surgical outcome prediction compared to standard spectral metrics and clinical predictors. We analysed interictal iEEG recordings from a retrospective cohort of patients who underwent surgical resection or ablation for focal epilepsy. Using Highly Comparative Time-Series Analysis (HCTSA), over 6,000 computational features were extracted per channel and benchmarked against the MNI normative iEEG atlas to compute region-specific normative *Z*-scores. Machine learning models were trained to localise the SOZ and forecast post-surgical seizure-free outcome (Engel Class I vs. Class II+), evaluated via leave-one-patient-out cross-validation. High-dimensional time-series profiling matched conventional spectral models in SOZ localisation accuracy, driven primarily by localised micro-transient jump dynamics and rapid auto-mutual information decay indexing focal interictal spikes. In contrast, post-surgical outcome prediction was governed by complementary feature domains—such as coarse-grained fluctuation scaling and phase-space trajectory divergence—which capture widespread, spatially dispersed network instabilities beyond the immediate SOZ, achieving an AUC of 0.75 and 70.0% accuracy under leave-one-patient-out cross-validation. Normative high-dimensional time-series profiling identifies non-linear micro-transient abnormalities that reflect widespread network instability beyond the localised SOZ. This objective framework provides a powerful tool for future research into prediction of SOZ and surgical outcome and can potentially be applied to studying interictal network dysfunction related to cognitive and psychiatric comorbidities of epilepsy.

## Introduction

Epilepsy is a global health priority affecting over 70 million individuals worldwide, with a substantial proportion of cases presenting focal seizures [Beghi, 2020; Thijs et al., 2019]. Despite the proliferation of over twenty anti-seizure medications, approximately 30% of patients suffer from drug-resistant epilepsy (DRE), failing to achieve seizure control through pharmacological therapy [Kwan and Brodie, 2000; Perucca et al., 2023]. For many of these individuals, resective or ablative surgery targeting the epileptogenic zone (EZ), which can be defined as the zone of primary organization of seizures [Bartolomei et al., 2017], remains the most effective pathway toward long-term seizure freedom [Engel et al., 2012; Ryvlin et al., 2014]. Nevertheless, surgical success rates remain suboptimal, with between 30% and 50% of patients failing to achieve post-operative seizure freedom following surgery for focal epilepsy, particularly among non-lesional cases [Tellez-Zenteno et al., 2005; Jobst and Cascino, 2015; Cardinale et al., 2019]. Outcome predictors that have been identified through meta-analyses of focal epilepsy surgical series include etiology of lesional pathology [Avigdor et al., 2026], with better seizure-free outcomes for tumours, hippocampal sclerosis and focal cortical dysplasia; and epilepsy duration prior to surgery, with longer durations of epilepsy being associated with poorer outcomes at group level [Bjellvi et al., 2019]. It can be postulated that both of these factors seem likely to reflect effects on epileptogenic network properties, since different lesional etiologies may be associated with more or less focal network organisation [Bartolomei, 2024], and long duration of epilepsy has been associated with greater spatial extent of epileptogenic networks [Bartolomei et al., 2008; Chen et al., 2021]. Despite knowledge of these influences at group level, there is a pressing need for predictors of epilepsy surgical outcomes in relation to epileptogenic network extent at the individual patient level. A key challenge is how to accurately identify the localisation and extent of EZ using iEEG, and how to use this data to plan surgical strategy for each patient [Vakharia et al., 2018], including the challenging question of spatial boundaries of resection or ablation.

In clinical practice, EZ localisation relies heavily on identifying the seizure onset zone (SOZ) and early propagation patterns during electrographic seizures recorded via stereo-EEG (SEEG) or subdural grid recordings. Although ictal biomarkers from habitual seizures are considered essential for mapping epileptogenic networks [Bernabei et al., 2023; Bartolomei, 2024], relatively much more abundant interictal data are available per patient than ictal data and may be under-utilised. In addition, capturing optimally recorded spontaneous seizures during inpatient monitoring is not always achievable. While interictal abnormalities such as high-frequency oscillations (HFOs) and spikes show relation to EZ [Jacobs et al., 2012; Jirsa et al., 2017; Fabbri et al., 2025; Shi et al., 2024; Roehri et al., 2018], their clinical reliability for predicting EZ is hindered by heterogeneous patterns between patients [Karimi-Rouzbahani & McGonigal, 2024], variable relations between interictal abnormalities and EZ [Bartolomei et al., 2017; de Curtis et al., 2012], and the difficulty of distinguishing pathological features from physiological HFOs and spike-like activity in non-epileptogenic, functional tissue [Frauscher et al., 2017; Buzsáki & Da Silva et al., 2012; Kao et al., 2026]. A multi-centre SEEG study showed that spatial co-occurrence between interictal spike-gamma and preictal spiking best predicted surgical outcome at group level (area under the receiver operating characteristic curve of 0.82; [Abdallah et al., 2025]), yet clinicians’ visual interpretation of these macroscopic EEG features is subject to significant inter-rater variability [Spring et al., 2017; Abdallah et al., 2025]. In addition, limiting the use of vast amounts of interictal data to looking only for pre-defined, macroscopic EEG features may overlook more granular and potentially informative patterns embedded in neurophysiological signals. A key challenge in this context, beyond reliability and feasibility of signal processing methods, is distinguishing pathological from non-pathological signal patterns.

Normative neurophysiological mapping based on automated iEEG signal analysis has offered a promising solution to this challenge [Frauscher et al., 2018; Taylor et al., 2022; Bernabei et al., 2022; Alyas et al., 2025]. By compiling iEEG recordings from thousands of electrode contacts placed in non-involved, physiological cortical regions across large patient cohorts, statistical atlases of healthy human brain activity have been established [Rutherford et al., 2023]. A prominent example is the MNI iEEG atlas, which provides a comprehensive baseline of normal neurophysiological activity across awake and sleep states in diverse cortical areas [Frauscher et al., 2018]. Methodologically, establishing such normative atlases requires mapping electrode locations to common anatomical templates (e.g., the ICBM152 brain model) and deriving region-of-interest (ROI) specific statistical distributions (mean and standard deviation) of physiological features [Frauscher et al., 2018; Alyas et al., 2025]. Individual patient signals can then be benchmarked against these population norms using regional *Z*-score transformations, enabling researchers and clinicians to identify focal deviations from normality as potential markers of pathology [Alyas et al., 2025].

Landmark normative studies have applied this paradigm to epilepsy, using Z-score deviations within inter-ictal data to identify the likely SOZ, assuming that resting state inter-ictal activity of SOZ contacts differs from normative brain activity. However, these foundational approaches have primarily relied on a limited subset of signal features, such as spectral power in canonical frequency bands [Taylor et al., 2022; Woodhouse et al., 2025] or a combination of power and inter-channel coherence as a measure of functional connectivity [Bernabei et al., 2022; Pattnaik et al., 2025]. Although these spectral markers are informative, they likely neglect a large reservoir of information embedded within the temporal dynamics of the neural signal [Fulcher et al., 2013; Lubba et al., 2019], especially its non-linear and non-stationary properties. Neural time series, particularly in the context of epileptogenicity, exhibit non-linear deterministic, non-stationary, and chaotic properties that standard Fourier-based spectral analyses inherently fail to capture [Andrzejak et al., 2001; Stam, 2005; Jirsa et al., 2017; Usman et al., 2017; Cimbalnik et al., 2019]. Indeed, previous neurophysiological work has demonstrated that non-linear dynamical features reveal subtle focal alterations and network instabilities in interictal iEEG that are entirely invisible to conventional power spectral density [Lehnertz & Elger, 1998; Pijn et al., 1991; Andrzejak et al., 2012; Varotto et al., 2012; Cimbalnik et al., 2019]. More recently, we compared a set of non-linear metrics such as Approximate Entropy, Hjorth Complexity and Mobility against conventional power and coherence metrics and found significant predictive power in non-linear features in discerning SOZ contacts [Karimi-Rouzbahani & McGonigal, 2024]. We also extended these to connectivity methods and found that Directed Information flow which is a non-linear information-theory metric surpassed the linear frequency-domain methods in localisation [Karimi-Rouzbahani & McGonigal, 2025]. However, there remains a huge range of non-linear signal features which have not so far been examined in epilepsy cohorts. Moreover, the potential utility of non-linear signal features in investigating epileptogenic network properties and predicting surgical outcome in drug-resistant epilepsy remains largely unexplored.

In this work, we aimed to address this gap by applying a high-dimensional, normative time-series profiling framework to clinical interictal iEEG data, extracting over 6,000 signal features via the HCTSA framework [Fulcher and Jones, 2017; Fulcher et al., 2013]. This framework has previously been applied to neural activity patterns in consciousness states across sleep and anaesthesia [Leung et al., 2025; Luppi et al., 2026], cortical hierarchies [Shafiei et al., 2023], and psychiatric disorders such as schizophrenia, ADHD and autism spectrum disorder [Chen, 2023; Bryant et al., 2024].

In the context of focal epilepsy, which to our knowledge has not so far been studied using this approach, we hypothesised that (1) multi-featural continuous time-series analysis would capture subtle, sub-clinical micro-temporal dynamics that would equal or surpass conventional iEEG inter-ictal measures in their ability to detect SOZ and to predict epilepsy surgical outcome; (2) based on known multi-factorial influences on surgical outcome, qualitative differences might be seen in groups of mathematical features that would perform best in detecting SOZ from interictal time-series, versus those most predictive of surgical outcome.

## Methods

### Ethics statement

This study involved secondary analysis of pre-existing, de-identified human data originally collected under host institutional ethics approvals with participant informed consent. Secondary analysis was granted an ethics exemption by The University of Queensland Human Research Ethics Committee (2026/HE012518).

### Datasets

#### Normative Dataset

Baseline normative data were derived from Frauscher et al.’s MNI iEEG atlas [Frauscher et al., 2018], comprising intracranial recordings from epilepsy patients across Montreal Neurological Institute, Centre Hospitalier de l’Université de Montréal, and Grenoble-Alpes University Hospital (2010–2016). Inclusion criteria required ≥ 1 normal tissue channel (outside the SOZ, free of interictal discharges or slow-wave anomalies), precise peri-implant CT/MRI localisation, controlled recording conditions (≥ 72 hours post-implant and 2–12 hours post-seizure), and ≥ 200 Hz sampling frequency (covering 0.3–70 Hz Berger bands). Anatomical mapping involved linear registration of peri-implant images to pre-implant MRIs, non-linear registration to the ICBM152 brain model, and automatic segmentation into 132 grey matter labels. We analysed 60-second stable awake segments from 1,785 channels across 106 patients, clinically selected as healthy [Frauscher et al., 2017; Alyas et al., 2025].

#### Test Dataset

Model performance was evaluated using the clinical DS4100 dataset [Bernabei et al., 2022] comprising 4,100 electrode contacts across 55 patients (31 male, 24 female; mean age 32.5 years; Table S1) with drug-resistant focal epilepsy (60–120 SEEG or subdural ECoG contacts per patient). To ensure compatibility with the MNI normative atlas and reduce common-mode noise, monopolar contacts were converted to a bipolar montage (adjacent pairs within ≤ 10 mm, grey-matter restricted). Interictal data (≥ 2 hours clear of seizures) were resampled to 200 Hz, filtered (80 Hz low-pass, 1000th-order 0.5 Hz high-pass, 60 Hz line-noise removal), and assigned binary neurophysiologist ground-truth labels (373 SOZ, 3,727 non-SOZ).

### Power and Coherence Feature Extraction

Power and mean functional coherence features were extracted across five frequency bands (Delta: 0.5–4 Hz, Theta: 4–8 Hz, Alpha: 8–12 Hz, Beta: 12–30 Hz, Gamma: 30–80 Hz) [Bernabei et al., 2022; Taylor et al., 2022]. Spectral power density (*P_xx_*) was estimated using periodogram spectral analysis over the full signal length (*N*). Inter-channel phase interactions were evaluated via Magnitude-Squared Coherence 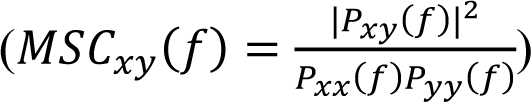 for all contact pairs using Welch’s method (1-second Hamming window, *f_s_* = 200 Hz, 50% overlap). Mean functional connectivity per contact was derived by averaging intra-patient pairwise coherence values (excluding self-connections) per band.

### High-Dimensional Feature Extraction (HCTSA)

To overcome the limitations of linear spectral power and connectivity [Taylor et al., 2022; Bernabei et al., 2022], we extracted >6,000 time-series features per contact using the HCTSA framework [Fulcher and Jones, 2017; Fulcher et al., 2013], encompassing non-linear correlation structures, information-theoretic measures, distribution properties, and stationarity checks (Figure 1). For DS4100, signals were evaluated across up to 5 distinct 60-second epochs per trial to capture temporal variance, whereas MNI segments were utilised in their entirety; all time series underwent rigorous artefact pruning and metadata synchronisation. Features were normalised using min-max bounds derived from the normative population.

**Figure 1.**
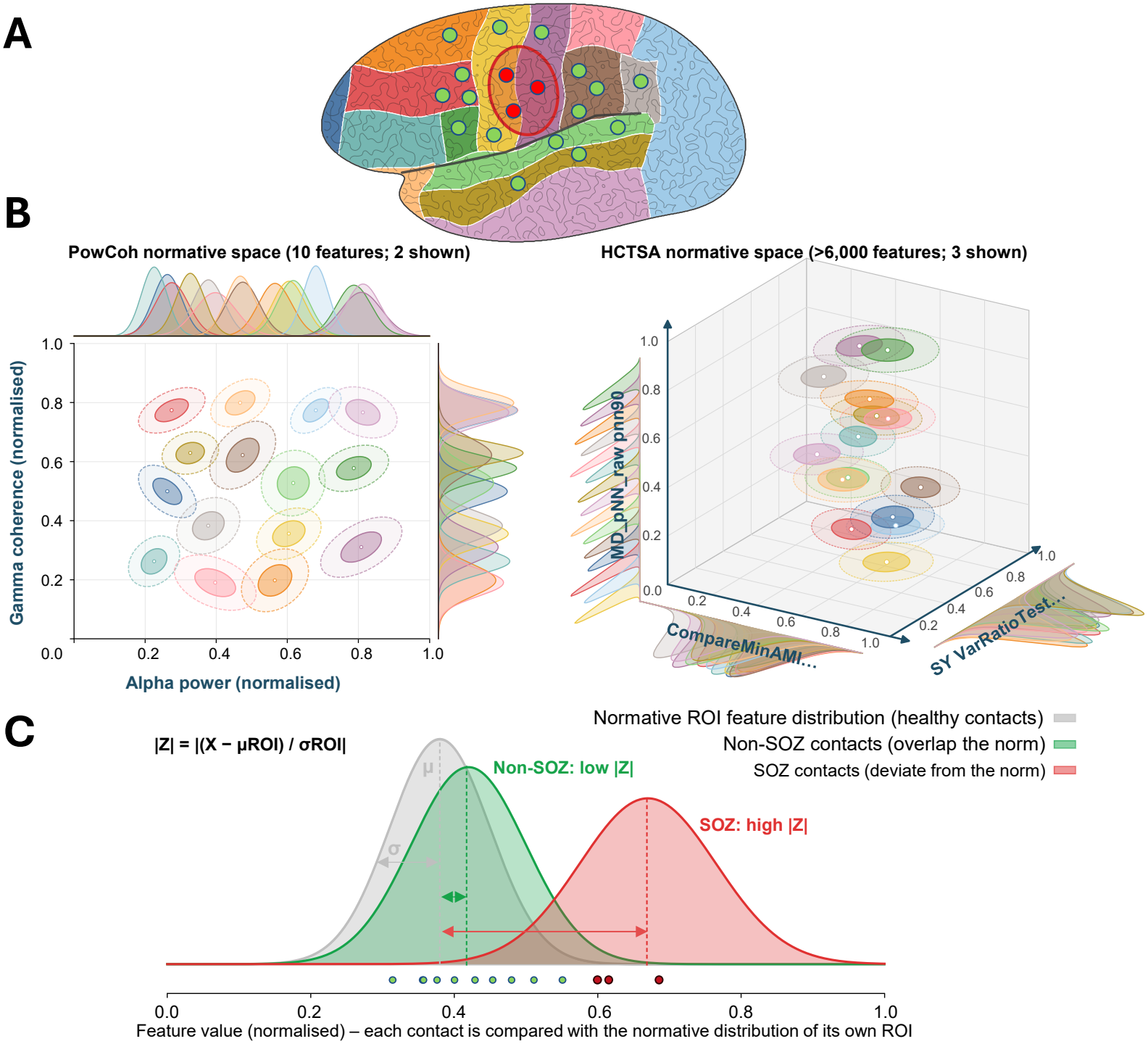
Atlas-based normative feature mapping and Z-scoring of intracranial EEG contacts. **(A)** Schematic lateral view of the cortical parcellation. An example electrode implantation is overlaid on the brain schematic. Non-SOZ contacts are shown in green and SOZ contacts in red, with the seizure onset zone outlined. **(B)** Normative feature spaces, with one Gaussian distribution per ROI estimated from normative (healthy) contacts of the MNI dataset. Colours correspond to ROIs shown in A. Ellipses show the 1σ (solid) and 2σ (dashed) contours, and the marginal densities are plotted along the axes. The PowCoh feature set (left; 10 features: band power and coherence in five frequency bands) is shown as a two-dimensional projection. The HCTSA feature set (right; >6,000 time-series features) is shown as a three-dimensional projection. Distinct ROI distributions overlap in any single projection, whereas additional feature dimensions can potentially separate them (e.g., the vertical feature dimension). **(C)** ROI-specific Z-scoring. Each contact is assigned to an atlas ROI according to its anatomical location. For each contact, the feature value X is compared with the normative mean (μ) and standard deviation (σ) of its own ROI, giving |Z|=|(X − μ_ROI)/σ_ROI|. Non-SOZ contacts (green) overlap the normative distribution (grey) and have low |Z|. SOZ contacts (red) are shifted away from it and have high |Z|. Dots below the axis indicate individual contacts.

### HFO-Spike Feature Extraction

To benchmark against established biomarkers, co-occurring high-frequency oscillation spikes (HFO-spikes)—which offer superior predictive power compared to isolated spikes or HFOs [Roehri et al., 2018; Shi et al., 2024; Fabbri et al., 2025]—were extracted across all iEEG channels using an automated detector [Chu et al., 2017]. At *F_s_* = 200 Hz, signals were filtered using an equiripple bandpass filter (passband: 60–85 Hz, 0.1 dB passband ripple; lower stopband edge: 50 Hz with 80 dB attenuation; upper stopband edge: 95 Hz with 40 dB attenuation) and Hilbert-transformed to yield amplitude envelopes (*A*(*t*) = |*H*(*x*_filt_(*t*))|). Candidate events exceeding the 85th percentile envelope threshold were merged if separated by < 5 ms and filtered for duration > 20 ms. Confirmed HFO-spikes met criteria including ≥ 3 zero-crossings, Fano factor < 1.0, prominence and peak voltage exceeding 95th percentiles, and ripple onset preceding peak amplitude (*C*_time_ < 0). Detections within Δ*t* ≤ 0.5 s were refractory-filtered, with channel spike counts stored as local features.

### Anatomical Mapping and Normative Abnormality Quantification

Electrode MNI coordinates (*x*, *y*, *z*) were mapped to 2 mm probabilistic regions using the Harvard-Oxford Atlas via MATLAB’s mni2atlas, balancing inter-subject anatomical variability and sparse coverage robustness while excluding unlabelled contacts [Desikan et al., 2006]. Grounded in the premise that epileptogenic tissue deviates from healthy baseline dynamics [Rutherford et al., 2023; Alyas et al., 2025], normative feature distributions (spectral power, coherence, and HCTSA) were derived independently per ROI from healthy MNI controls [Frauscher et al., 2018]. Following feature standardisation against MNI bounds, channel abnormality was quantified via absolute ROI-specific Z-scores (|*Z_i_*_,*f*_| = |(*X_i_*_,*f*_ − *μ*_norm,ROI_)/ *σ*_norm,ROI_|). Zero-variance baselines (*σ* = 0) were assigned *Z* = 0 for matching test values to ensure numerical stability. These absolute Z-scores formed the multidimensional abnormality matrix used for classification (Figure 1C).

### SOZ Channel Classification and Model Evaluation

To discriminate SOZ channels (defined as SOZ and resected tissue) from non-SOZ channels, we implemented a Random Forest (RF) classifier (100 decision trees, MinLeafSize=5, across 10 repetitions) within a Leave-One-Patient-Out cross-validation (LOPO-CV) framework across all 55 patients. Within each fold, preprocessing comprised quality control (removing features with > 90% non-finite training values), outlier clipping (0.03–99.7th percentiles), training-based mean imputation, dynamic random minority up-sampling, and training-derived standardisation. Model performance was quantified via area under the ROC curve (AUC-ROC), with out-of-fold scores rank-normalised; whereas all 55 patients contributed grey-matter-mapped contacts to pooled classification, subject-specific ROC AUC computation required at least one mapped SOZ and one mapped non-SOZ contact within labelled Harvard–Oxford grey-matter regions, yielding *n* = 38 evaluable patients (all of whom also had complete age and onset metadata for disease-duration analyses). Feature importance was assessed using Out-Of-Bag (OOB) Permuted Predictor Delta Error and Gini scores, while inter-fold feature concordance was evaluated via Spearman’s rank correlation (*ρ_s_*) and JZS Bayes Factors (BF_10_) across clinical strata.

### Surgical Outcome Prediction

To predict post-surgical outcomes from patient-level electrophysiological signatures (SOZ–Non-SOZ differential responses for HCTSA and PowCoh) and clinical metadata, we implemented a multivariate Random Forest framework across seven feature configurations (Clin_Only, HCTSA_Only, PowCoh_Only, HCTSA_PowCoh, Clin_HCTSA, Clin_PowCoh, and All_Features) using Leave-One-Patient-Out cross-validation (100 iterations, 150 trees per ensemble, with training fold minority up-sampling). To prevent data leakage, pre-processing and dimensionality reduction—compressing HCTSA features via PCA to 10 orthogonal components to match PowCoh dimensions—were strictly confined to training subjects, with test data projected onto the training PCA subspace. Performance was quantified via out-of-fold accuracy, accuracy variance, and macro-averaged AUC-ROC. Feature importances were extracted via OOB Permuted Predictor Delta Error, with HCTSA importances re-projected onto original feature spaces using normalized squared loading weights.

### Statistical Analysis

All metric comparisons were evaluated in MATLAB using Bayesian hypothesis testing with Jeffrey–Zellner–Siow (JZS) Cauchy priors. Patient-level AUC performance was benchmarked against empirical chance distributions from 1,000 label-shuffling permutations. Unpaired and paired Bayesian *t*-tests assessed above-chance classification (*H*_1_ vs. *H*_0_) and feature set differences, respectively. A Bayesian ANOVA evaluated classification AUC against four factors based on available published labels —Surgical Outcome (Engel I vs. II+), Target Location, Pathology (Lesional vs. Non-lesional), and Recording Modality (sEEG vs. ECoG)—excluding under-sampled regions with *n* < 3 (insular, frontoparietal, parietal, mesiofrontal).

## Results

### High-Dimensional HCTSA vs. Power-Coherence Features in Discerning SOZ

To evaluate whether expansive time-series profiling of short segments of inter-ictal iEEG data via HCTSA could match or exceed the performance of standard power-coherence features (PowCoh) in discerning the seizure onset zone (SOZ), we benchmarked normative Z-score abnormality models across our patients using leave-one-patient-out cross-validation. Across all pooled intracranial contacts, the high-dimensional HCTSA features achieved a global AUC-ROC of 0.7064, comparable to the global AUC of 0.7208 obtained by conventional PowCoh features (Figure 2A, left column). Evaluating performance on an individual patient basis (*n* = 38 patients with both SOZ and non-SOZ contacts mapped to grey-matter ROIs and complete clinical metadata) demonstrated no evidence for difference (BF_10_=0.462) between the AUC-ROC values of HCTSA (median = 0.8415) and PowCoh (median = 0.8462), with highly consistent interquartile ranges across the cohort (IQR = 0.35 for both feature spaces; Figure 2A). We also observed consistent performance between patients across the two feature sets (Figure S1).

**Figure 2.**
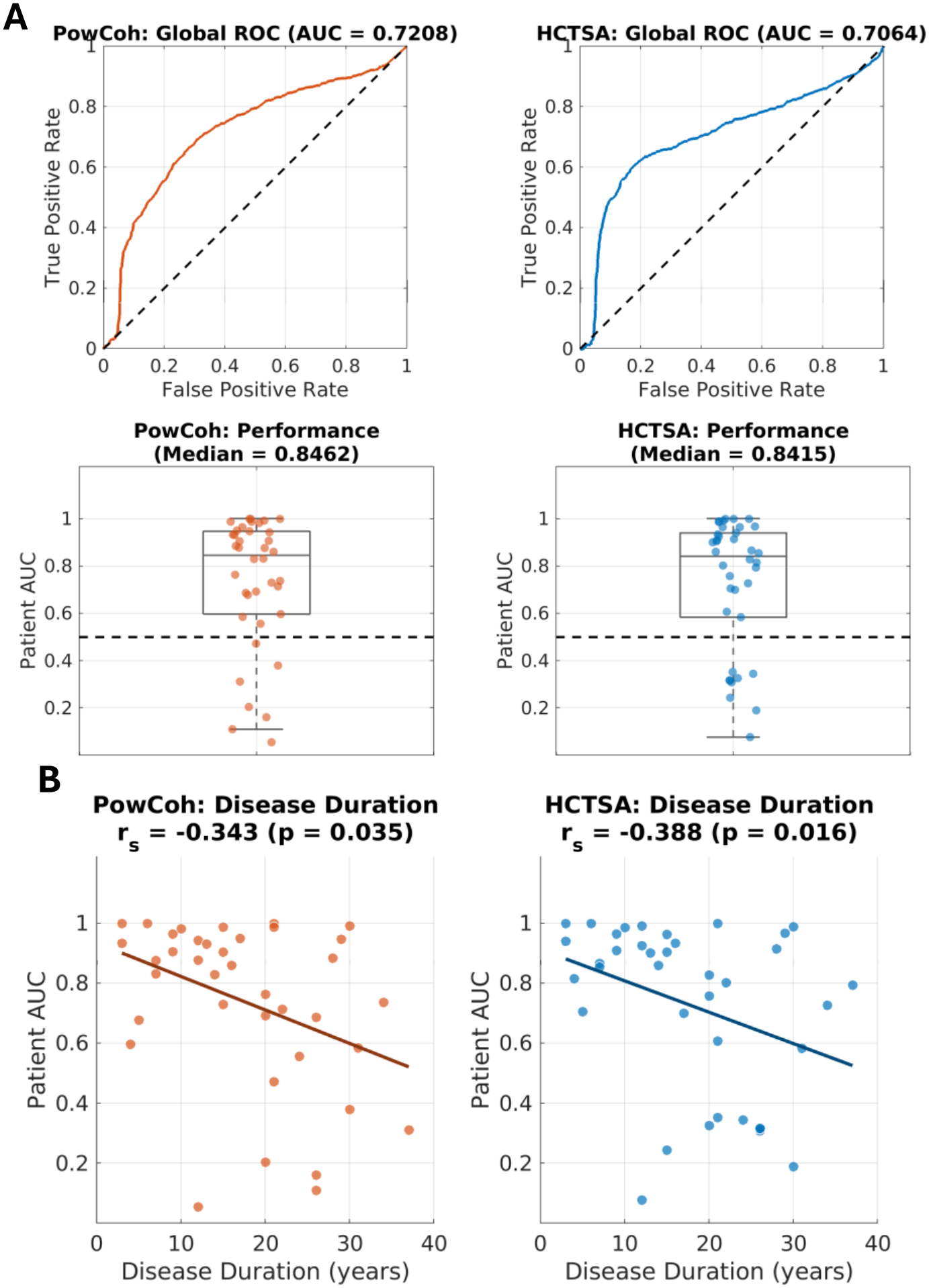
SOZ Localisation performance and association with Epilepsy duration across feature sets. (A) Receiver operating characteristic (ROC) curves (left) and subject-averaged Area Under the Curve (AUC) distributions (right) evaluating Seizure Onset Zone classification performance across patients. Results compare standard Power and Coherence metrics (PowCoh, left) against high-dimensional time-series features (HCTSA, right). Red Bayes Factors (*BF*_10_) shown on top of box plots indicate evidence for difference from chance. (B) Spearman rank correlation scatter plots displaying the relationship between individual subject SOZ localisation AUCs and epilepsy duration (years) across evaluable patients (*n* = 38 with both SOZ and non-SOZ grey-matter-mapped contacts and recorded age of onset) for PowCoh Z-scores (left) and HCTSA features (right).

We then tested to see if, as in previous studies the network characteristics changed with the duration of epilepsy [Bernabei et al., 2022, Shahabi et al., 2023]. While individual subject AUCs derived from conventional PowCoh z-scores correlated negatively with disease duration (*r_s_* = −0.343, *p* = 0.035), high-dimensional HCTSA dynamics showed a numerically similar inverse correlation (*r_s_* = −0.388, *p* = 0.016; paired permutation *p* = 0.537, Steiger’s *Z* = −0.504, *p* = 0.614; Figure 2B). This suggests that complex non-linear time-series features can also capture progressive, long-term epileptogenic network disruptions similar to conventional spectral power and coherence features.

Stratifying patient-averaged AUC scores across clinical subgroups confirmed consistent performance between the HCTSA and PowCoh feature sets (Figure S2). There was insufficient evidence (BF_10_ <3) for any difference between AUCs for surgical successes (0.842 for HCTSA vs. 0.867 for PowCoh) and surgical outcome (0.845 vs. 0.832). There was insufficient evidence (BF_10_<3) for any difference between non-lesional and lesional patients in both HCTSA and PowCoh feature sets as well as no evidence for any difference between ECoG (0.804 for HCTSA vs. 0.714 for PowCoh) and SEEG recording modalities (0.864 vs. 0.875).

Collectively, these results establish that high-dimensional time-series profiling via HCTSA performs on par with established power-coherence feature sets in localising the SOZ while providing enhanced sensitivity to chronic disease-related network alterations.

### Feature Analysis Reveals Non-Linear Micro-Transient Signal Dynamics in Identifying SOZ

To elucidate the specific signal features underpinning SOZ identification, we evaluated feature importance rankings across patient folds for both feature spaces (Figure 3, Figure S3). Within conventional features, SOZ discrimination was dominated by high-frequency synchronisation and spectral power. Coherence in the Alpha and Gamma bands emerged as the two most predictive features across the cohort, followed by Power in Gamma band, Coherence in Beta band, and Power in Delta band (Figure 3A). Lower-frequency power metrics, including Alpha and Beta Power, contributed minimally to classification performance (Figure 3A). These findings reinforce the critical role of high-frequency synchrony and local gamma-band dynamics as fundamental electrophysiological signatures for delineating seizure onset zones.

**Figure 3.**
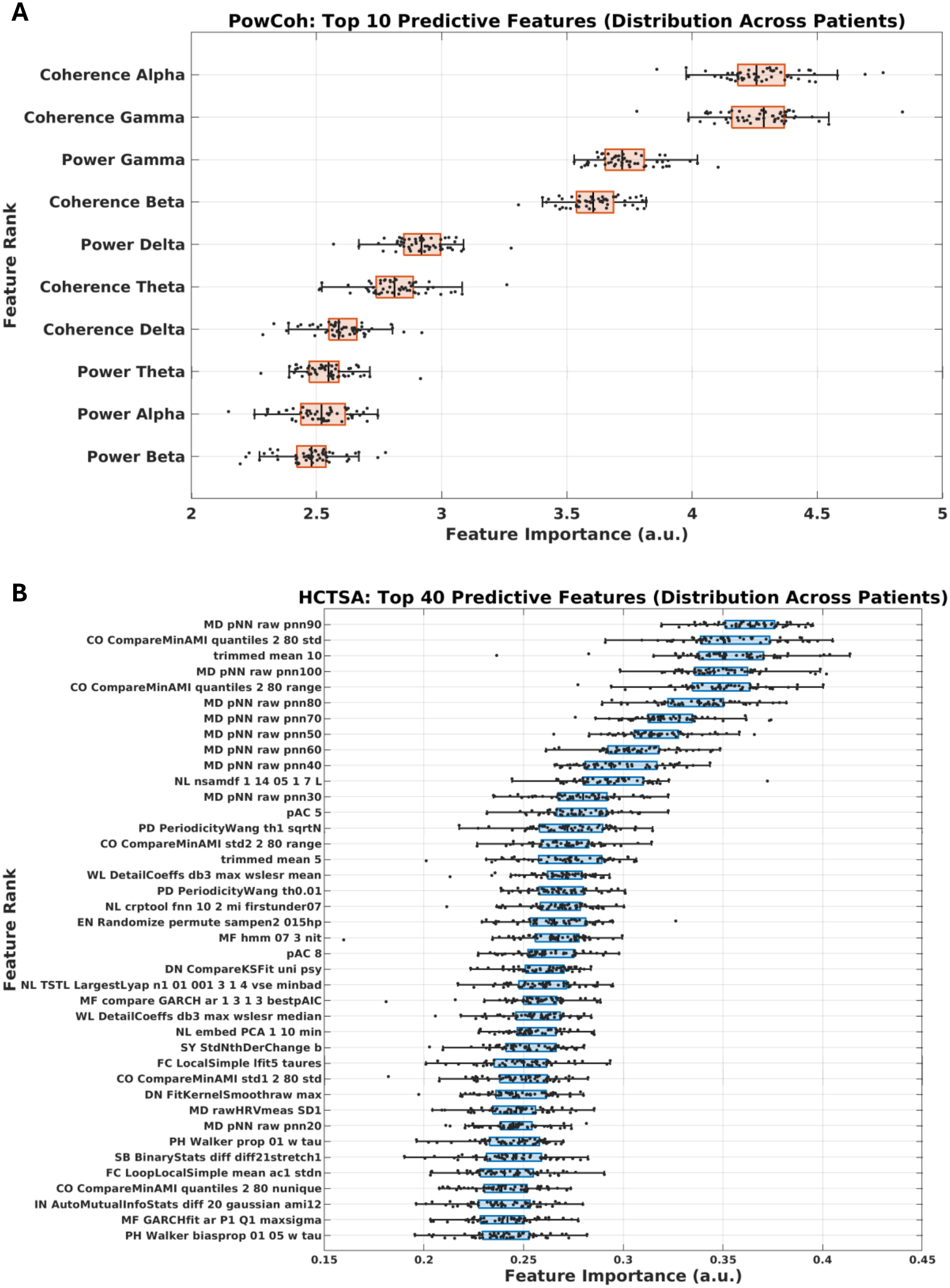
Predictive Feature Importance Rankings Driving SOZ Discrimination. Box plots displaying Out-Of-Bag Permuted Predictor Delta Error distributions for top-ranking features across leave-one-patient-out cross-validation folds. **(A)** Top 10 predictive features for conventional spectral power and coherence (PowCoh) metrics. **(B)** Top 40 predictive features within the high-dimensional HCTSA feature library, highlighting micro-transient changes in voltage amplitude (MD pNN family) and non-linear auto-mutual information statistics (CO CompareMinAMI).

In contrast, top-ranking HCTSA features for SOZ localisation captured fine-scale micro-temporal dynamics rather than standard band-power profiles (Figure 3B). This domain was led by the MD_pNN family (pnn80, pnn90, pnn100), which quantifies the proportion of successive sample-to-sample voltage changes exceeding a given amplitude threshold—thereby indexing localised micro-transients (rapid, short-lived voltage excursions) within the continuous recording rather than visually scored epileptiform spikes or micro-electrode action-potential spikes. Non-linear auto-mutual information features (CO_CompareMinAMI quantiles) and robust central-tendency metrics (trimmed_mean) also ranked among the top contributors across patients (Figure 3B).

Heatmap analysis across individual leave-one-patient-out iterations confirmed that these top-ranked features maintained stable importance profiles without fold-to-fold instability, demonstrating that normative HCTSA models leverage consistent, generalisable temporal features rather than over-fitting to patient-specific patterns (Figure S3). Thus, the normative HCTSA framework consistently leverages fine-grained micro-transient dynamics and non-linear information storage to robustly identify epileptogenic tissue across patient cohorts.

### Feature Distributions Indicate Increased Abnormality in Resected Tissue

Exemplar traces contrasting normal baseline activity with elevated pathological dynamics across the top five distinct HCTSA feature families are shown in Figure 4A. To examine how these top-ranked features separate resected epileptogenic tissue from spared cortex at the contact level, we compared class-specific probability density distributions of absolute normative Z-scores (|*Z*|) across resected and spared channels (Figure 4B; Figure S4). In the HCTSA feature space, the top 10 predictive metrics displayed prominent right-skewed tail shifts toward higher |*Z*| values in resected channels relative to spared tissue (Figure 4B). This separation was led by the MD_pNN family (spanning Ranks #1, #4, and #6–#10, including pnn90, pnn100, and pnn80), alongside non-linear auto-mutual information statistics (CO_CompareMinAMI quantiles; Ranks #2 and #5) and robust central tendency (trimmed_mean_10; Rank #3), confirming that elevated deviations across fine-grained micro-transient and non-linear dimensions distinguish resected tissue. By comparison, within conventional PowCoh features, class divergence was restricted primarily to high-frequency coherence (Alpha and Gamma; Ranks #1–#2), whereas lower-frequency power metrics overlapped heavily near baseline (Figure S4A). Aggregating across the top 10 features confirmed a stronger rightward density shift and superior cumulative separation between resected and spared channels for HCTSA relative to the full 10-feature PowCoh set (Figure S4B).

**Figure 4.**
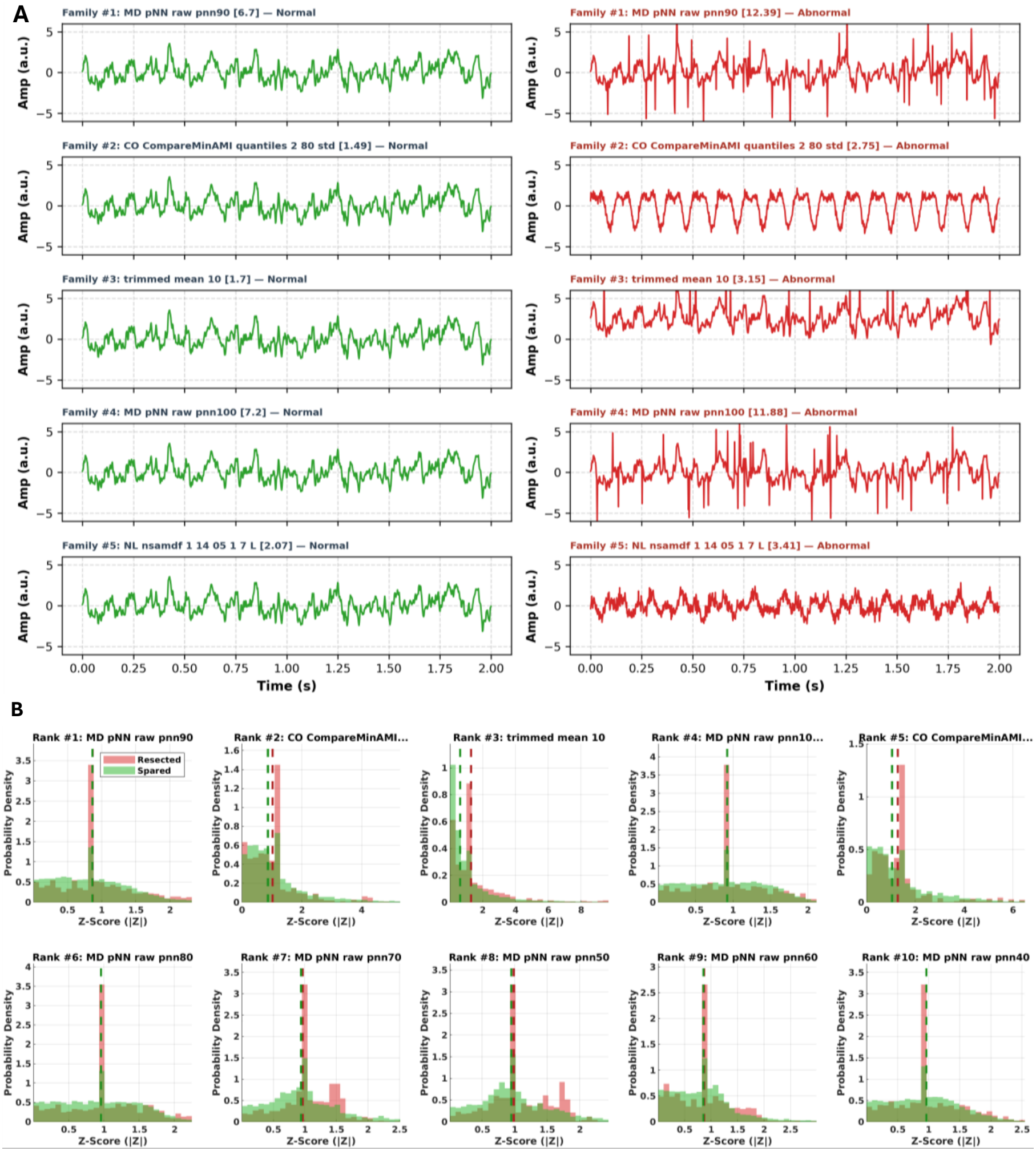
Exemplar HCTSA traces and contact-level abnormality distributions across resected and spared tissue. **(A)** Normal baseline (left, green) versus elevated pathological (right, red) exemplar traces across the top five distinct HCTSA feature families: (1) MD_pNN_raw_pnn90 (successive voltage differences indexing rapid micro-transients), (2) CO_CompareMinAMI_quantiles_2_80_std (non-linear auto-mutual information and temporal memory decay), (3) trimmed_mean_10 (robust central tendency sensitive to heavy tails and extreme excursions), (4) NL_nsamdf_1_14_05_1_7_L (non-linear scaling and structural complexity), and (5) pAC_5 (short-lag periodic autocorrelation). Bracketed numbers show computed feature values. **(B)** Probability density distributions of absolute normative Z-scores (|*Z*|) in resected (red) versus spared (green) contacts—with dashed vertical lines marking group means—for the top 10 PowCoh features (top) and top 10 HCTSA features (bottom).

### High-Dimensional Features Predict Treatment Outcome

A critical question during invasive monitoring is whether a patient will achieve post-surgical seizure freedom. Although clinical variables such as lesion status, epileptogenic zone location, and epilepsy duration correlate with surgical outcome at the group level [Ryvlin et al., 2014; Avigdor et al., 2026], we evaluated whether normative electrophysiological features improve individual outcome prediction by training models on clinical features alone (Clin_Only), electrophysiological features alone (HCTSA_Only, PowCoh_Only), and their combinations (Figure 5).

**Figure 5.**
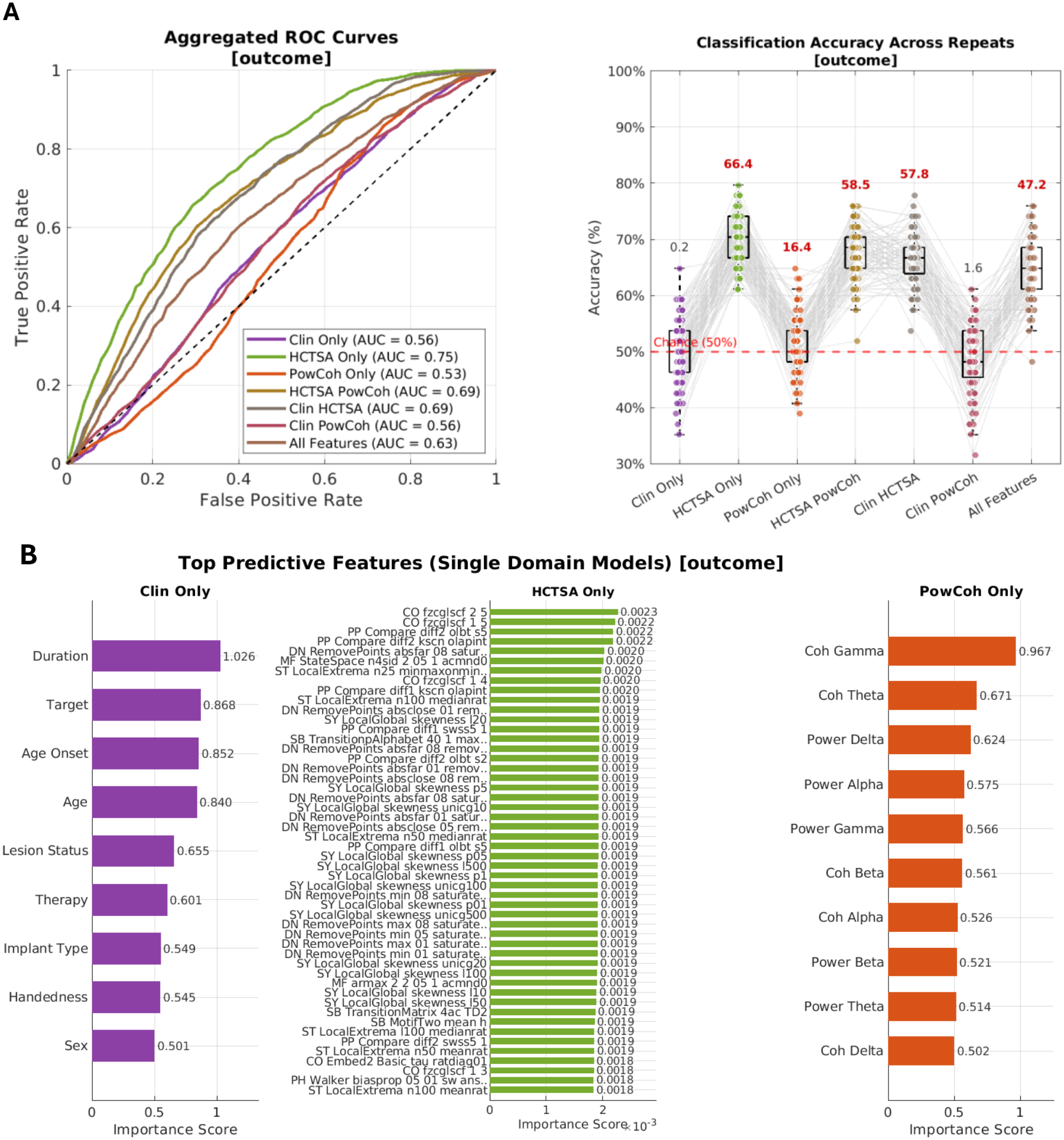
Post-Surgical Seizure Outcome Prediction and Predictor Importance. **(A)** Receiver operating characteristic (ROC) curves (left) and cross-validation accuracy distributions across 100 repetitions (right) comparing seven feature configurations for predicting post-surgical outcome under Leave-One-Subject-Out cross-validation. Dashed line denotes chance-level accuracy. **(B)** Predictor importance rankings for single-domain outcome models, showing available clinical parameters (left), HCTSA dynamic metrics (centre), and PowCoh metrics (right).

Across all tested models, HCTSA_Only achieved the highest outcome prediction performance in left-out patients, yielding an aggregated ROC AUC of 0.75 and a mean accuracy of 70% across repeats (Figure 5A). This significantly outperformed chance (50%; BF_10_ = 66.4) and provided decisive evidence over clinical information alone (BF_10_ = 48.0 vs. Clin_Only). In contrast, PowCoh_Only showed poor predictive capability (AUC = 0.53, accuracy = 50.4%), performing comparably to Clin_Only (AUC = 0.56, accuracy = 48.9%). Combining HCTSA with clinical features (Clin_HCTSA, AUC = 0.69, accuracy = 69.1%) or with PowCoh (HCTSA_PowCoh, AUC = 0.69, accuracy = 67.8%) retained moderate predictive strength (BF_10_ = 30.6 and 37.6 vs. Clin_Only, respectively) without exceeding standalone HCTSA_Only, while the fully integrated model (All_Features, AUC = 0.63, accuracy = 67.2%) similarly underperformed relative to HCTSA alone. Together, these results demonstrate the capacity of high-dimensional HCTSA profiling to predict surgical outcome.

Feature importance ranking within the top-performing HCTSA domain revealed that outcome prediction was governed by a multi-faceted set of non-linear and multi-scale dynamic properties (Figure 5B). The highest-ranked predictor was CO_fzgclscf_2_5 (0.0023), belonging to the linear and non-linear autocorrelation algorithm family, which measures short-range temporal memory decay and non-stationarity in neural time series. This was closely accompanied by PP_Compare metrics (0.0019–0.0022), which evaluate phase-space geometry and trajectory shifts across first- and second-order differences, capturing fine-scale dynamic instability and rapid voltage transients. Furthermore, DN_RemovePoints (0.0019–0.0020) and ST_LocalExtrema (0.0019–0.0020) features contributed strongly, likely reflecting the predictive value of sensitivity to high-amplitude transient spikes and local waveform sharpness. Finally, time-reversal asymmetry and multi-scale state-space metrics (SY_LocalGlobal, MF_StateSpace) showed that surgical failure is characterised by widespread, asymmetric dynamic instabilities that extend into unresected network nodes. To examine this broader spectrum of complementary dynamical properties, the set of top-performing HCTSA feature families was visualised (Figure 6; spanning coarse-grained correlation structures, subspace model identification, distributional skewness, symbolic dynamics, and embedded attractor geometry). Visual inspection of these exemplar traces confirms that elevated feature abnormality scores reflect distinct, fine-scale waveform distortions and non-linear transitions that distinguish resected epileptogenic zones from spared cortex, demonstrating that post-operative outcome prediction relies on complex, non-linear dynamical features indexing the spatial extent of the broader epileptogenic network.

**Figure 6.**
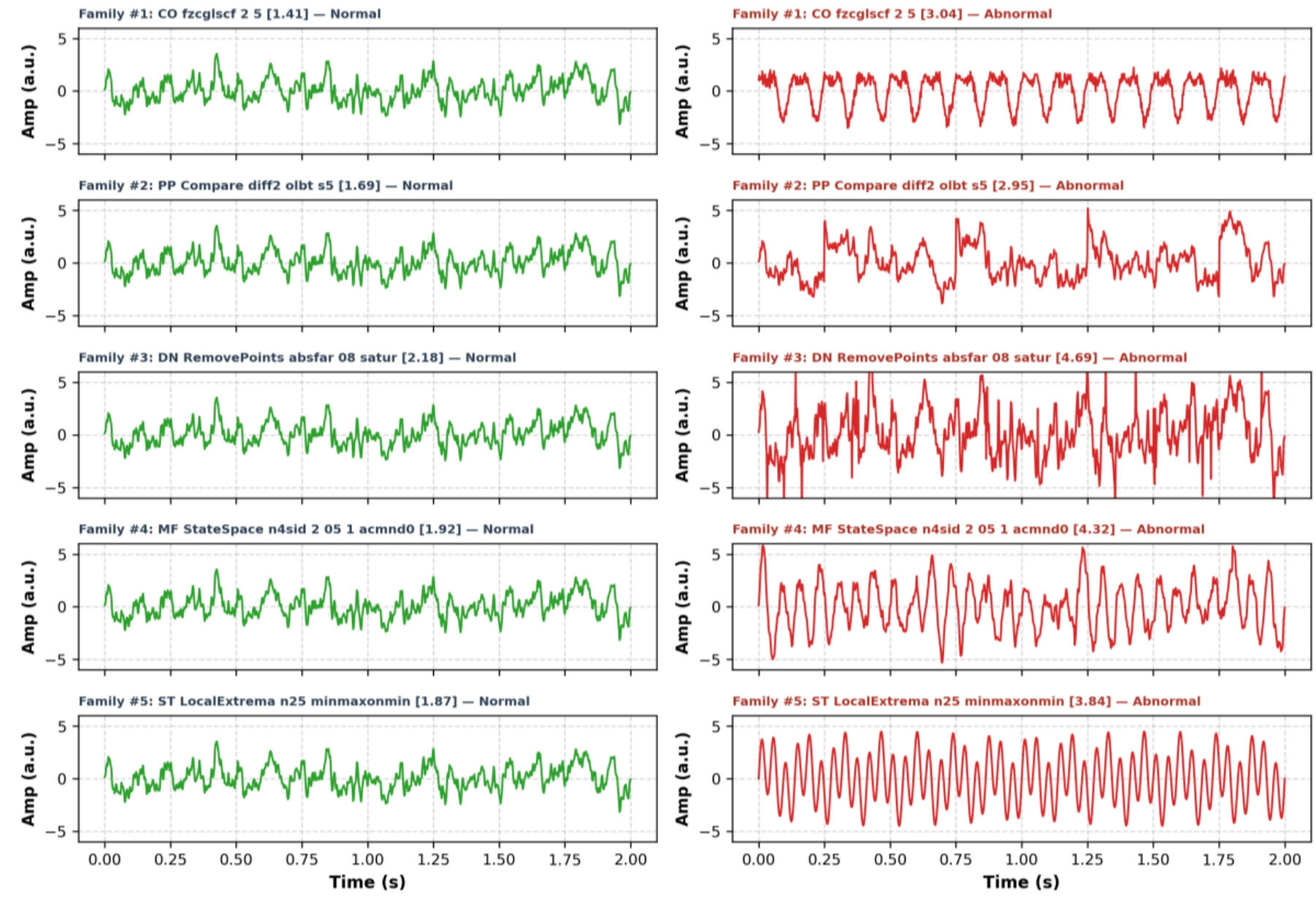
Exemplar Time-Series Traces and Computed Feature Values Across Top 5 HCTSA Distinct Feature Families. Representative normal baseline EEG traces (left column, green) and abnormal/enhanced pathological traces (right column, time-series length = 2.0 s, amplitude in arbitrary units [a.u.]) for the second set of 5 distinct HCTSA feature families: (1) CO fzcglscf 2 5 (coarse-grained fluctuation complexity and scaling structure across time scales), (2) PP Compare diff2 olbt s5 (non-linear pairwise difference distribution capturing local trajectory variations), (3) DN RemovePoints absfar 08 satur (quantifying outlier amplitude extremes and signal saturation limits), (4) MF StateSpace n4sid 2 05 1 acmnd0 (subspace state-space system identification measuring linear dynamical properties), and (5) ST LocalExtrema n25 minmaxonmin (local extremum density and oscillatory rhythm variation). Bracketed numerical values indicate computed feature scores comparing normal versus abnormal states.

Correlation and distribution analyses of clinical predictors confirmed that while certain clinical parameters covary significantly with outcome such as lesion status (|*r*| = 0.31, *p* = 0.0239), while metrics like age (BF_10_=0.743), age of onset (BF_10_=1.007), and duration (BF_10_=0.978) offered anecdotal or no evidence for outcome discrimination on their own (Figure S5). Therefore, the available clinical information *per se* was not enough to predict treatment outcome in this group-level analysis, whereas the HCTSA performed better in predicting the treatment outcome than either clinical variables alone, or the conventional PowCoh features.

### Sensitivity of High-Dimensional Features to Widespread Abnormalities Explains Outcome Predictive Power

Next, we wondered what could explain the differing power of high-dimensional HCTSA and PowCoh features in predicting surgical outcome. One hypothesis is that differences in spatial spread play a key role, driven by the observation that a more widespread SOZ tends to lead to a poorer resection outcome. Accordingly, we hypothesised that high-dimensional HCTSA features capture broader, more spatially dispersed pathological network abnormalities across the cortex compared to conventional spectral power and coherence metrics, thereby providing superior sensitivity to un-resected network instability.

To test this, we quantified the cortical distribution of the top 20% most abnormal channels across the top 10 features for each feature set (Figure 7). Evaluating the maximum spatial extent (bounding diameter across abnormal contacts) revealed a significantly greater cortical span for HCTSA features (Mean = 153.64 ± 3.53 mm) compared to conventional PowCoh features (Mean = 149.19 ± 4.91 mm; Student’s *t*-test: *t* = 2.2093, *p* = 0.0202; Mann-Whitney *U*: *U* = 76.0000, *p* = 0.0268). Furthermore, the mean nearest-neighbour distance among top abnormal channels demonstrated significantly greater spatial dispersion for the top 10 HCTSA (Mean = 0.24 ± 0.17 mm) than for PowCoh (Mean = 0.08 ± 0.05 mm; Student’s *t*-test: *t* = 2.7097, *p* = 0.0072; Mann-Whitney *U*: *U* = 82.0000, *p* = 0.0086). Together, these findings demonstrate that whereas conventional spectral features index focal, spatially restricted alterations, normative HCTSA profiling captures widespread, distributed network abnormalities across the brain—helping to explain its superior prognostic utility for forecasting post-surgical seizure freedom.

**Figure 7.**
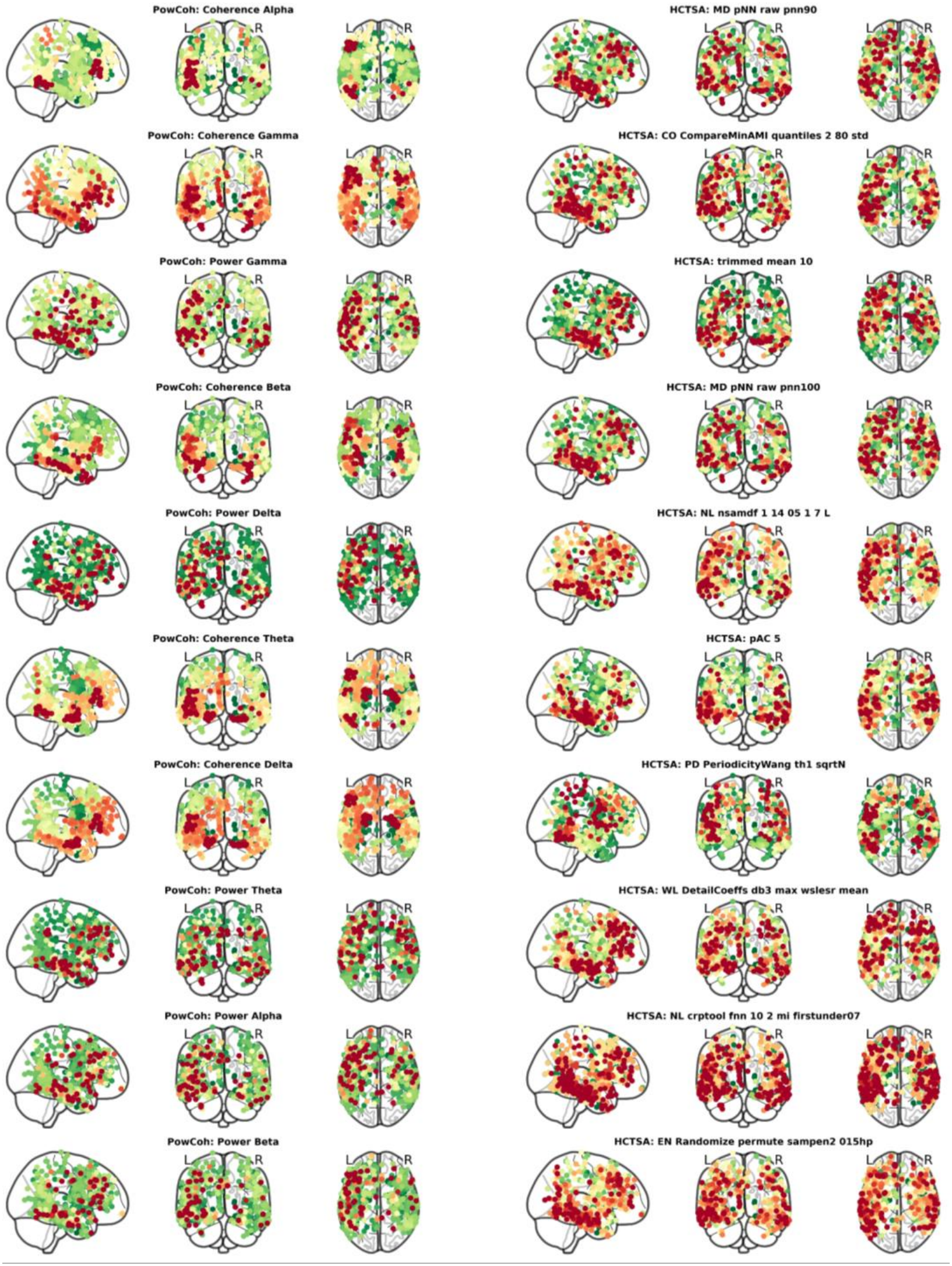
Spatial Topology of Normative Abnormalities Across Feature Sets. Glass brain projections (sagittal, coronal, and axial views) comparing the cortical distribution of normalised normative abnormalities (|Z| ∈ [0,1]; Green: normal vs. Red: abnormal) across all intracranial contacts for the 10 conventional Power-Coherence features (PowCoh, left columns) and the top 10 distinct high-dimensional time-series features (HCTSA, right columns).

### Spatial Abnormality Divergence Explains Difference in Outcome

While multivariate HCTSA models predicted surgical outcome across the cohort (c.f., Figure 5A), univariate group comparisons of the top-ranked feature (CO_fzgclscf_2_5) did not differ significantly between successful and failed outcomes (Mann–Whitney *p* = 0.86), underscoring the value of high-dimensional, multi-featural profiling for outcome prediction. Nonetheless, to provide an illustrative spatial view of how contact-level abnormalities can pattern in individual patients, Figure 8 displays two contrasting examples. In an illustrative patient achieving seizure freedom (Engel I / Success), elevated feature abnormalities were concentrated primarily within resected contacts relative to spared tissue (BF_10_ = 1.27 × 10^3^; Figure 8, top row). Conversely, in an illustrative patient with persistent seizures (Engel II+ / Failure), higher abnormality values were observed across spared, non-resected contacts compared with resected tissue (BF_10_ = 9.31 × 10^5^; Figure 8, bottom row). Because surgical outcomes are shaped by multiple patient-specific factors and univariate group differences were not significant, these two cases serve only as qualitative illustrations rather than group-level proof—consistent with the broader view that incomplete sampling of epileptogenic network abnormalities can limit surgical success [Ryvlin et al., 2014] when interpreted alongside clinical context.

**Figure 8.**
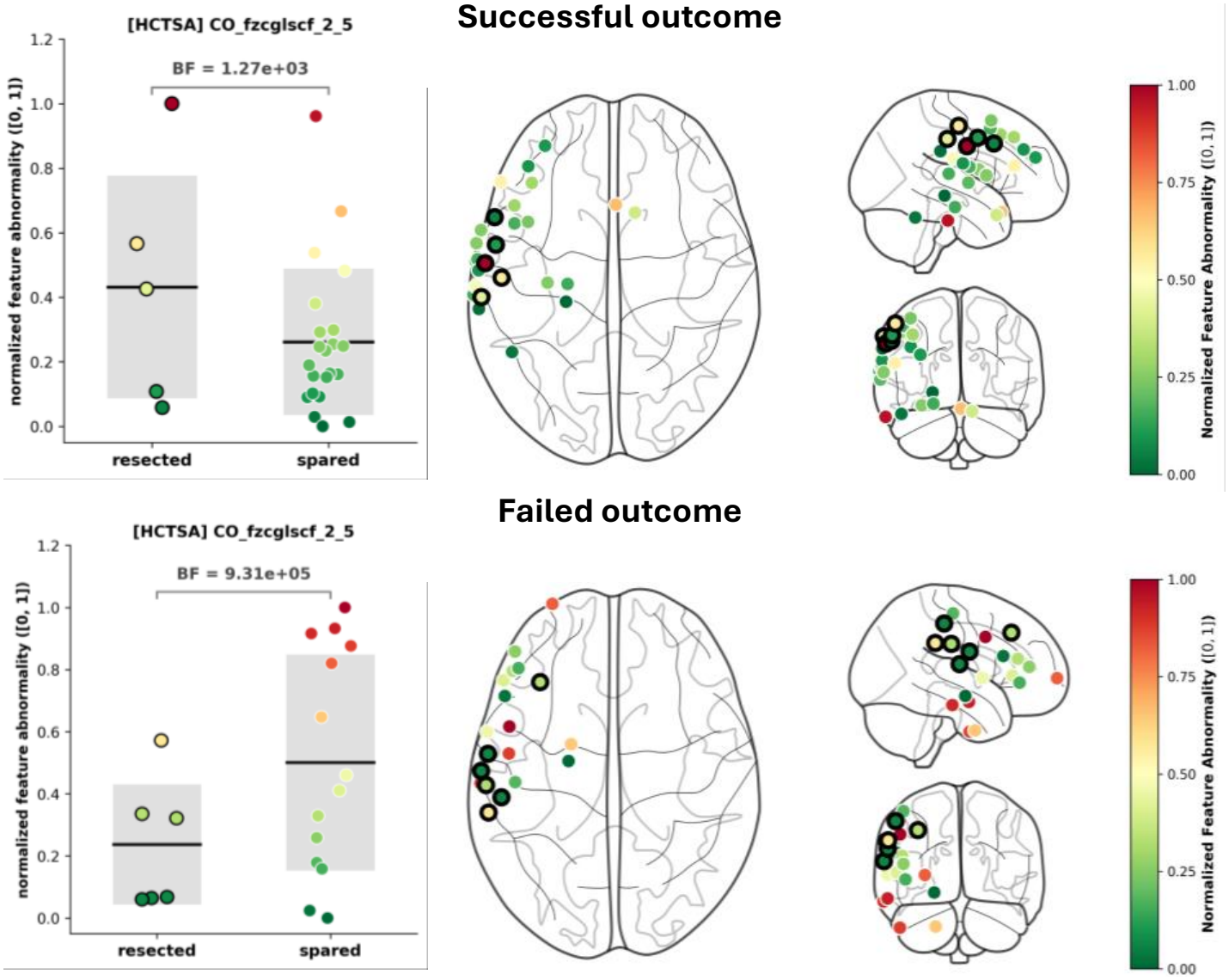
Illustrative contact-level spatial topology of CO_fzgclscf_2_5 abnormality in two individual patients. **(Top Row)** Illustrative patient with seizure freedom (Engel Class I / Success). *Left:* Contact-level normalised abnormality (*Z* ∈ [0,1]) in resected versus spared contacts (BF_10_=1.27×10^3^; horizontal bar = mean, shaded area = mean ± SD). *Right:* Glass brain projections showing higher-abnormality contacts (red/orange) predominantly within the resected zone (black-outlined markers) and lower-abnormality contacts (green) across spared tissue. **(Bottom Row)** Illustrative patient with persistent seizures (Engel Class II+ / Failure), showing higher abnormality in spared contacts than resected contacts (BF_10_=9.31×10^5^; white-outlined markers indicating spared high-abnormality contacts). Note that univariate group-level differences in this feature were not statistically significant across the cohort.

### Conventional Co-Occurring HFO-Spiking Rate Fails to Identify SOZ

To benchmark normative time-series profiling against established biomarker candidates—co-occurring interictal high-frequency oscillation (HFO)-spikes (or gamma-spikes), which often outperform isolated spikes or HFOs [Roehri et al., 2018; Shi et al., 2024; Fabbri et al., 2025; Abdallah et al., 2025]—we evaluated interictal HFO-spike rates for SOZ discrimination (Figure S6). HFO-spike rate showed near-chance localisation (global AUC = 0.4653; subject-averaged median AUC = 0.5236), well below PowCoh (median AUC = 0.8462) and HCTSA (median AUC = 0.8415; cf. Figure 2A), and did not correlate with epilepsy duration (*r_s_* = −0.146, *p* = 0.383; Figure S6B). These findings highlight the advantage of continuous normative time-series profiling over standalone HFO-spike rates in this cohort.

## Discussion

In this study, we introduced a high-dimensional normative time-series profiling framework, applied to short segments of interictal iEEG data, to identify the seizure onset zone (SOZ) and study relation to post-surgical outcomes in patients with drug-resistant focal epilepsy. By mapping time-series features extracted via HCTSA against the MNI normative atlas, our framework shifts the focus from conventional linear spectral power and coherence toward comprehensive dynamical profiling of interictal iEEG data. Our findings demonstrate two central principles: first, normative time-series profiling achieves SOZ delineation accuracy on par with standard spectral metrics while capturing distinct micro-transient dynamics that are more strongly associated with epilepsy duration; second, high-dimensional dynamical profiling significantly outperforms conventional spectral metrics and available clinical parameters in forecasting post-surgical seizure freedom.

### Micro-Transient Dynamics vs. Spectral Markers in SOZ Localisation

Previous normative mapping studies in epilepsy have primarily focused on power spectral density across canonical frequency bands [Taylor et al., 2022] or combined spectral power with inter-channel coherence to quantify localised functional connectivity [Bernabei et al., 2022]. While these linear metrics successfully establish baseline regional abnormalities, they inherently overlook non-linear deterministic dynamics, non-stationarities, and transient phase couplings embedded within interictal electrophysiological signals.

A key takeaway of our findings is the clear dissociation between features optimising focal localisation versus those governing global prognosis. Localisation is fundamentally a spatial-isolation problem solved best by features sensitive to sharp, high-amplitude voltage fluctuations (MD pNN micro-transients and auto-mutual information shifts) that highlight the local irritative zone. Conversely, prognosis depends both on spatial network properties (localisation and spatial extent) and network stability. Features such as coarse-grained temporal scaling (CO_fzgclscf_2_5) and phase-space divergence (PP_Compare) capture global non-linear distortions that span well beyond the resected margins. When these distributed dynamical abnormalities persist in unresected tissue, resection or ablation surgery may fail, helping to explain why multi-scale HCTSA profiling was more successful in forecasting surgical outcome than static spectral power.

In our cohort, conventional power-coherence models and high-dimensional HCTSA models yielded equivalent overall localisation performance for the seizure onset zone. However, feature importance analyses revealed fundamental mechanistic distinctions between the two paradigms. Consistent with prior literature establishing high-frequency synchrony as a primary interictal hallmark of local epileptogenicity [Jacobs et al., 2012; Grinenko et al., 2018; Bernabei et al., 2022], SOZ discrimination in the interictal power-coherence framework was heavily dominated by Alpha and Gamma band coherence, alongside Gamma band power. Lower-frequency power metrics contributed minimally and exhibited overlapping distributions relative to healthy normative baselines.

In interictal iEEG, elevated normative deviations in MD_pNN and related features reflect a higher prevalence of micro-transients—brief, high-amplitude voltage fluctuations and sharp transitions—occurring on fast timescales. Importantly, these computational metrics quantify continuous time-series structure rather than applying clinical waveform criteria (morphology, duration, and field distribution) for interictal epileptiform discharges or recording single-unit/multi-unit spikes [de Curtis et al., 2012]. Biophysically, because intracranial macro-electrode signals reflect summed post-synaptic potentials across local pyramidal populations [Da Silva, 2013], abrupt sample-to-sample voltage excursions (MD_pNN) likely index sub-threshold bursts of hypersynchronous synaptic currents, paroxysmal depolarising shifts, and impaired local inhibitory restraint [de Curtis et al., 2012; Wendling et al., 2016]. Concurrently, altered auto-mutual information decay (CO_CompareMinAMI) and coarse-grained correlation scaling (CO_fzgclscf_2_5) reflect shifts in cortical microcircuit excitation–inhibition balance and intrinsic temporal integration windows [Shafiei et al., 2023; Lehnertz & Elger, 1998], while non-linear phase-space trajectory deviations (PP_Compare) capture waveform asymmetry and dynamic instability characteristic of networks operating near critical seizure transitions [Andrzejak et al., 2012; Jirsa et al., 2017]. Thus, continuous time-series profiling captures subtle, sub-clinical micro-temporal dynamics rooted in synaptic and circuit-level dysfunction that remain invisible to conventional band-power or discrete event-counting approaches.

Furthermore, non-linear auto-mutual information measures quantify time-lagged information storage and dynamic complexity beyond standard linear autocorrelation functions [Andrzejak et al., 2001; Stam, 2005]. In healthy physiological tissue, neural signals exhibit a smooth decay in mutual information over increasing time delays, reflecting flexible, high-entropy dynamic states [Lehnertz & Elger, 1998]. Seizure onset zone channels demonstrated marked abnormal deviations in auto-mutual information quantiles (Figure 4), indicating altered information decay rates that point to either hypersynchronous deterministic driver dynamics or reduced dynamical complexity in epileptogenic networks, in keeping with previous work using permutation entropy [Bratu et al., 2024].

### Relation of Network Disruption to Disease Duration

A critical insight from our analysis is that both feature spaces exhibited significant inverse relationships between localisation performance and epilepsy duration. This inverse relationship aligns with network-level models of epilepsy [Jirsa et al., 2017; Bernabei et al., 2022], which posit that long-standing focal epilepsy may induce progressive, widespread secondary epileptogenesis and structural or functional network reorganisation over time, as suggested by both ictal [Bartolomei et al., 2008] and interictal [Bernabei et al., 2022; Bartolomei et al., 2013] group level quantified measures. We could postulate that, as gradual changes in epileptogenic threshold occur and background connectivity degrades, the localised contrast between the primary SOZ and non-SOZ tissue would weaken. Notably, high-dimensional HCTSA features showed a numerically comparable inverse relationship with disease duration to standard power-coherence metrics (without a significant difference between correlation magnitudes), suggesting that both capture progressive network changes over years of active disease. This observation could also be relevant to investigating effects of epilepsy on brain networks more generally: cognitive impairment and psychological or psychiatric manifestations, present in the inter-ictal period, may reflect brain network dysfunction [Gelinas & Khodagholy, 2025; Hingray et al., 2019] and micro-feature signal analysis of interictal iEEG could provide an avenue for studying this.

### Augmenting Post-Surgical Seizure Outcome Prediction

While spectral power and coherence metrics are well-suited for pinpointing localised high-frequency abnormalities, they exhibited near-chance performance when predicting overall post-surgical seizure freedom. Available clinical parameters alone, such as epilepsy duration and lesion status, which have been shown to be predictive of surgery outcome in meta-analyses [Avigdor et al., 2026; Bjellvi et al., 2019], yielded weak prognostic capability. In contrast, standalone high-dimensional time-series features achieved superior accuracy in forecasting post-surgical outcome, providing decisive statistical evidence over both clinical and conventional spectral models.

This disparity in predictive power stems from the underlying physiology of surgical failure. Post-surgical seizure freedom depends not only on whether the primary focal onset region was excised, but on whether the remaining non-resected neural network possesses sufficient dynamic stability to prevent seizure recurrence [Engel et al., 2012; Najm et al., 2013; Ryvlin et al., 2014]. Standard band power and inter-channel coherence capture static, localised properties of individual brain regions. In contrast, features within the HCTSA library evaluate cross-scale temporal stability, non-stationary variance, and non-linear phase-space trajectories. These features capture widespread, subtle dynamic instabilities across non-SOZ contacts that signal a broader, diffuse epileptogenic network as we showed in Figure 7. This aligns with studies flagging the need for analysing epilepsy as a network disorder using network analyses [Larivière et al., 2021]. When these dynamic abnormalities extend beyond the proposed surgical boundary, resection may be insufficient to halt seizure generation. Furthermore, combining HCTSA features with spectral or clinical metadata provided no additional predictive gain, indicating that high-dimensional time-series profiling natively subsumes the informative variance present in standard clinical variables and canonical frequency bands. An important question in epilepsy surgery is how to delineate the margins of cortex that must be resected to result in seizure freedom [Andrews et al., 2020]. Since the “volume needed to resect” of SOZ plus early spread remains an entity that is difficult to measure and decide upon for individual patients, detailed signal profiling may represent a means to investigate this question more quantitatively in iEEG series, harnessing relatively under-utilised interictal data to inform this important clinical question.

### Comparison with Interictal HFO-Spike Markers

High-frequency oscillations and co-occurring HFO-spikes have been highlighted as candidate biomarkers for localising epileptogenic tissue [Jacobs et al., 2012; Frauscher et al., 2017; Fabbri et al., 2025]. However, automated interictal HFO-spike detection rates in our dataset demonstrated near-chance localisation performance for labelled SOZ and showed no relationship with disease duration.

This outcome highlights several known clinical limitations of conventional discrete event detectors. First, physiological HFOs generated during cognitive tasks or sleep in healthy tissue frequently overlap in amplitude and spectral profile with pathological HFOs [Frauscher et al., 2017; Buzsáki & Da Silva et al., 2012]. Second, discrete event detectors rely on predefined amplitude or power envelope thresholds that struggle under fluctuating background signal-to-noise ratios. Instead of forcing continuous iEEG data into binary event classifications, normative time-series profiling treats the continuous signal as a complex dynamic state. Thirdly, focal epilepsy clinical datasets are known for their heterogeneity, reflecting different epilepsy etiologies, cerebral localisation, extent of EZ, duration of epilepsy, etc. and the precise relation of interictal biomarkers to SOZ may vary in different clinical scenarios. By benchmarking continuous micro-transient dynamics against region-specific normative baselines derived from normative datasets of control tissue, our framework bypasses manual or automated thresholding biases, resulting in greater diagnostic robustness.

### Methodological Considerations and Limitations

Several limitations of this study warrant consideration. First, the clinical cohort incorporated a mix of electrocorticography grids and SEEG depth electrodes. Although subgroup analyses confirmed consistent model performance across implant types, these modalities sample distinct spatial volumes, ranging from cortical surfaces to deep gray matter structures and are known to be associated with different efficacy in localisation at group level [Jehi et al. 2021]. Second, only interictal data were analysed here and compared to labelled SOZ contacts, rather than directly combining signal from inter-ictal, preictal and ictal iEEG in each patient, which arguably would have brought further information and potentially increased accuracy of outcome prediction. Thirdly, while high-dimensional profiling extracts thousands of features, many correspond to abstract mathematical operations. Translating these abstract metrics into knowledge informing both neurophysiological mechanisms and clinical practice will require further biophysical computational modelling [Wendling et al., 2016], such as neural mass or Virtual Epileptic Patient models [Jirsa et al., 2017]. The use of computational approaches in clinical practice is not accessible to most teams and may be perceived as being challenging to use [Abdallah et al., 2025]. Next, some clinical data labels were not available to us, notably, histopathological lesion type, which might have boosted surgical outcome prediction by clinical variables. Finally, while our models were cross-validated across multi-centre data using leave-one-patient-out schemes, prospective validation in prospective surgical cohorts remains an essential step.

## Data Availability

Normative MNI intracranial dataset can be found at https://mni-open-ieegatlas.research.mcgill.ca/ and the multicentre HUP dataset can be found at https://openneuro.org/datasets/ds004100/versions/1.1.3. The code we developed for this work can be found at https://github.com/HamidKarimi-Rouzbahani/iEEG_atlas_profiling.

## Acknowledgments

We thank the Mater Foundation and Mater Research Institute for supporting this study. HKR was supported by a Mater Betty McGrath Health Care Delivery and Innovation Seeding Grant (3592) and a Queensland Health Clinical Research Fellowship (2025003213).

## Supplementary Materials

**Table S1.** Demographics of patients.

| **Age** | **Sex** | **Hand** | **Outcome** | **Engel** | **Therapy** | **Implant** | **Resection target** | **Lesion status** | **Onset age** |
|---|---|---|---|---|---|---|---|---|---|
| **40-49** | F | R | F | 3A | ABLATION | SEEG | FRONTAL | n/a | 10-19 |
| **20-29** | M | L | S | 1D | RESECTION | ECOG | FRONTAL | LESIONAL | 0-9 |
| **30-39** | M | R | S | 1B | RESECTION | ECOG | TEMPORAL | LESIONAL | 0-9 |
| **30-39** | M | L | S | 1B | RESECTION | ECOG | FRONTOPARIETAL | NON-LESIONAL | 10-19 |
| **20-29** | F | L | S | 1C | RESECTION | ECOG | TEMPORAL | LESIONAL | 0-9 |
| **50-59** | F | L | F | 4A | RESECTION | ECOG | TEMPORAL | NON-LESIONAL | 50-59 |
| **40-49** | F | L | F | 2C | RESECTION | ECOG | TEMPORAL | NON-LESIONAL | 30-39 |
| **50-59** | F | R | S | 1A | RESECTION | ECOG | TEMPORAL | LESIONAL | 30-39 |
| **20-29** | F | L | F | 2A | RESECTION | ECOG | TEMPORAL | NON-LESIONAL | 10-19 |
| **20-29** | M | L | S | 1D | RESECTION | ECOG | FRONTAL | LESIONAL | 10-19 |
| **30-39** | F | L | S | 1D | RESECTION | ECOG | TEMPORAL | LESIONAL | 0-9 |
| **20-29** | M | n/a | S | 1B | RESECTION | ECOG | TEMPORAL | LESIONAL | 20-29 |
| **40-49** | F | R | S | 1B | RESECTION | ECOG | TEMPORAL | NON-LESIONAL | 20-29 |
| **30-39** | F | n/a | S | 1D | RESECTION | ECOG | TEMPORAL | NON-LESIONAL | 30-39 |
| **30-39** | M | R | S | 1A | RESECTION | ECOG | TEMPORAL | LESIONAL | 20-29 |
| **40-49** | F | L | S | 1B | RESECTION | ECOG | TEMPORAL | NON-LESIONAL | 20-29 |
| **30-39** | M | R | S | 1A | RESECTION | ECOG | TEMPORAL | NON-LESIONAL | 0-9 |
| **40-49** | F | R | S | 1B | RESECTION | ECOG | TEMPORAL | NON-LESIONAL | 20-29 |
| **20-29** | F | R | F | 3A | ABLATION | SEEG | FRONTAL | LESIONAL | 0-9 |
| **40-49** | F | n/a | F | 3A | ABLATION | ECOG | MESIOTEMPORAL | NON-LESIONAL | 20-29 |
| **50-59** | F | R | S | 1A | ABLATION | SEEG | MESIOTEMPORAL | LESIONAL | 40-49 |
| **30-39** | M | L | S | 1A | RESECTION | SEEG | TEMPORAL | LESIONAL | 10-19 |
| **30-39** | M | n/a | S | 1A | RESECTION | ECOG | TEMPORAL | LESIONAL | 30-39 |
| **20-29** | F | n/a | S | 1A | ABLATION | ECOG | MESIOTEMPORAL | NON-LESIONAL | 22 |
| **40-49** | F | L | S | 1B | ABLATION | SEEG | MFL | NON-LESIONAL | 20-29 |
| **50-59** | F | L | F | 3A | ABLATION | SEEG | MESIOTEMPORAL | NON-LESIONAL | 40-49 |
| **30-39** | M | n/a | S | 1B | RESECTION | SEEG | FRONTAL | LESIONAL | 0-9 |
| **30-39** | M | R | F | 2A | ABLATION | SEEG | MESIOTEMPORAL | NON-LESIONAL | 30-39 |
| **30-39** | M | L | F | 4A | ABLATION | SEEG | MESIOTEMPORAL | LESIONAL | 20-29 |
| **20-29** | M | L | S | 1A | ABLATION | SEEG | PARIETAL | LESIONAL | 0-9 |
| **40-49** | F | L | S | 1B | ABLATION | SEEG | MESIOTEMPORAL | NON-LESIONAL | 20-29 |
| **30-39** | M | R | S | 1C | ABLATION | SEEG | MESIOTEMPORAL | NON-LESIONAL | 10-19 |
| **30-39** | M | n/a | S | 1D | ABLATION | SEEG | MESIOTEMPORAL | LESIONAL | 10-19 |
| **30-39** | M | n/a | S | 1D | RESECTION | SEEG | TEMPORAL | LESIONAL | 0-9 |
| **10-19** | M | n/a | S | 1A | RESECTION | SEEG | TEMPORAL | NON-LESIONAL | 0-9 |
| **20-29** | M | n/a | S | 1A | ABLATION | SEEG | TEMPORAL | LESIONAL | 10-19 |
| **10-19** | M | R | S | 1B | ABLATION | SEEG | INSULAR | LESIONAL | 0-9 |
| **30-39** | M | R | F | 2A | ABLATION | SEEG | MFL | NON-LESIONAL | 0-9 |
| **30-39** | M | R | F | 3A | ABLATION | SEEG | INSULAR | NON-LESIONAL | 0-9 |
| **40-49** | F | n/a | S | 1A | RESECTION | SEEG | TEMPORAL | NON-LESIONAL | 10-19 |
| **30-39** | F | n/a | F | 3A | ABLATION | SEEG | MESIOTEMPORAL | NON-LESIONAL | 10-19 |
| **40-49** | F | L | S | 1D | ABLATION | SEEG | MESIOTEMPORAL | NON-LESIONAL | 10-19 |
| **30-39** | F | L | S | 1D | ABLATION | SEEG | MESIOTEMPORAL | LESIONAL | 10-19 |
| **20-29** | M | n/a | F | 3A | RESECTION | SEEG | TEMPORAL | LESIONAL | 0-9 |
| **50-59** | M | L | F | 2A | ABLATION | SEEG | FRONTAL | NON-LESIONAL | 0-9 |
| **20-29** | F | L | F | 2A | ABLATION | SEEG | FRONTAL | NON-LESIONAL | 0-9 |
| **20-29** | F | R | S | 1A | RESECTION | SEEG | TEMPORAL | LESIONAL | 10-19 |
| **40-49** | F | R | S | 1A | RESECTION | SEEG | TEMPORAL | NON-LESIONAL | 0-9 |
| **20-29** | F | L | F | 3A | RESECTION | SEEG | FRONTAL | LESIONAL | 10-19 |
| **20-29** | F | L | S | 1A | ABLATION | SEEG | FRONTAL | LESIONAL | 0-9 |
| **30-39** | F | L | F | 3A | ABLATION | SEEG | TEMPORAL | LESIONAL | 10-19 |
| **30-39** | M | L | S | 1A | ABLATION | SEEG | MESIOTEMPORAL | LESIONAL | 0-9 |
| **20-29** | M | n/a | F | 2A | ABLATION | SEEG | MESIOTEMPORAL | NON-LESIONAL | 10-19 |
| **20-29** | F | L | F | 3A | RESECTION | SEEG | FRONTAL | LESIONAL | 0-9 |
| **20-29** | M | L | F | 3A | RESECTION | SEEG | MESIOTEMPORAL | NON-LESIONAL | 10-19 |

**Figure S1.**
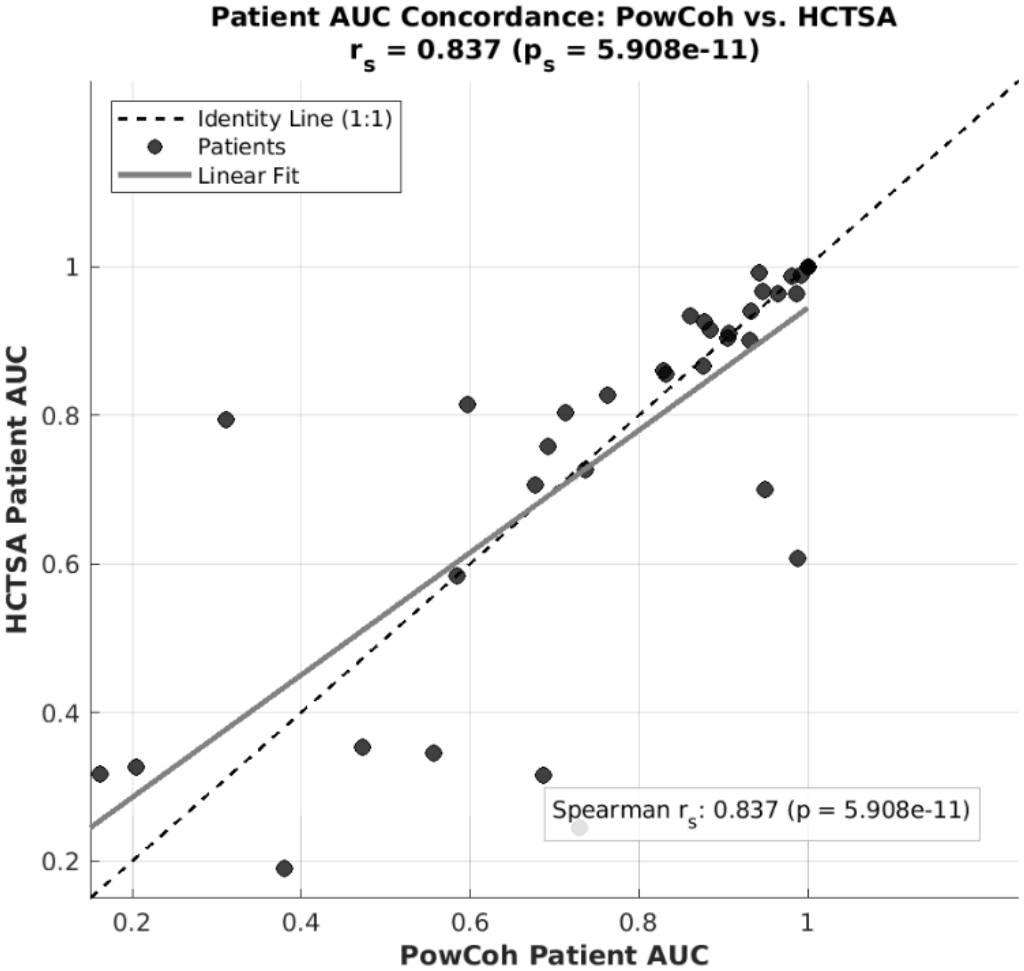
Patient-level classification performance concordance between PowCoh and HCTSA feature models. Scatter plot displaying individual patient Area Under the Receiver Operating Characteristic Curve (AUC) values derived from Power-Coherence (PowCoh, x-axis) versus high-throughput time-series analysis (HCTSA, y-axis) feature sets. The solid gray line indicates the linear regression fit, while the dashed black diagonal represents the 1:1 identity line (*y* = *x*).

**Figure S2.**
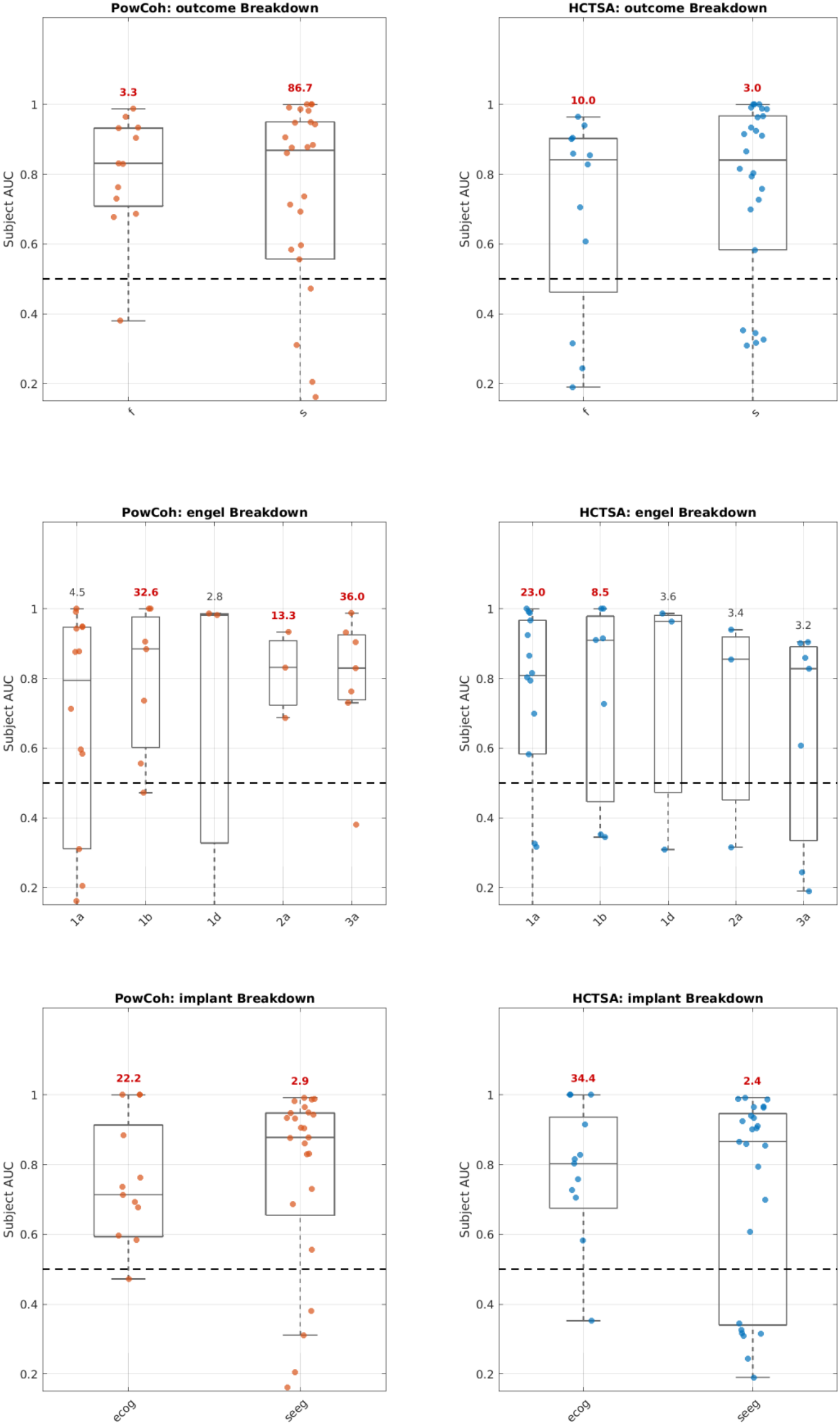
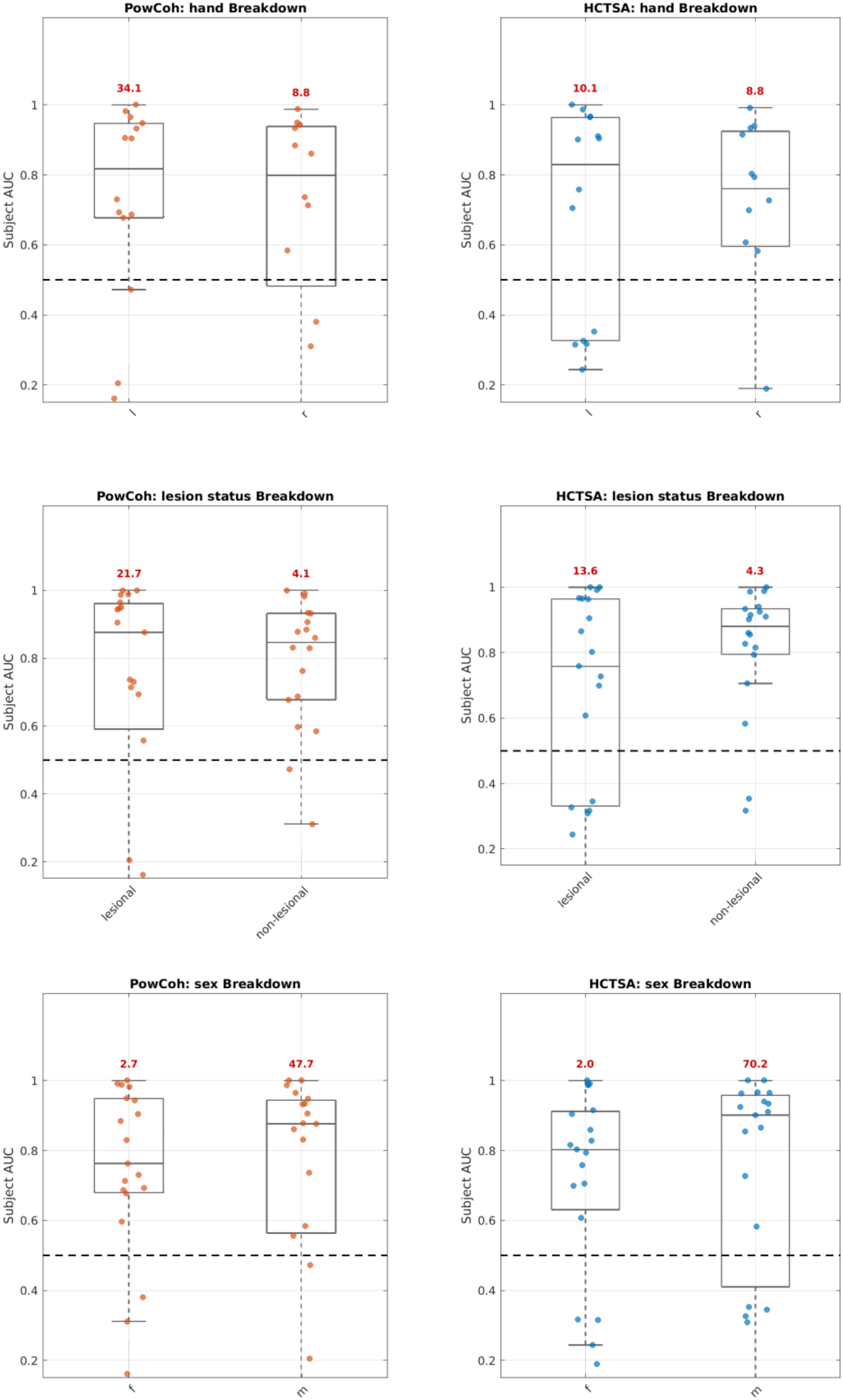
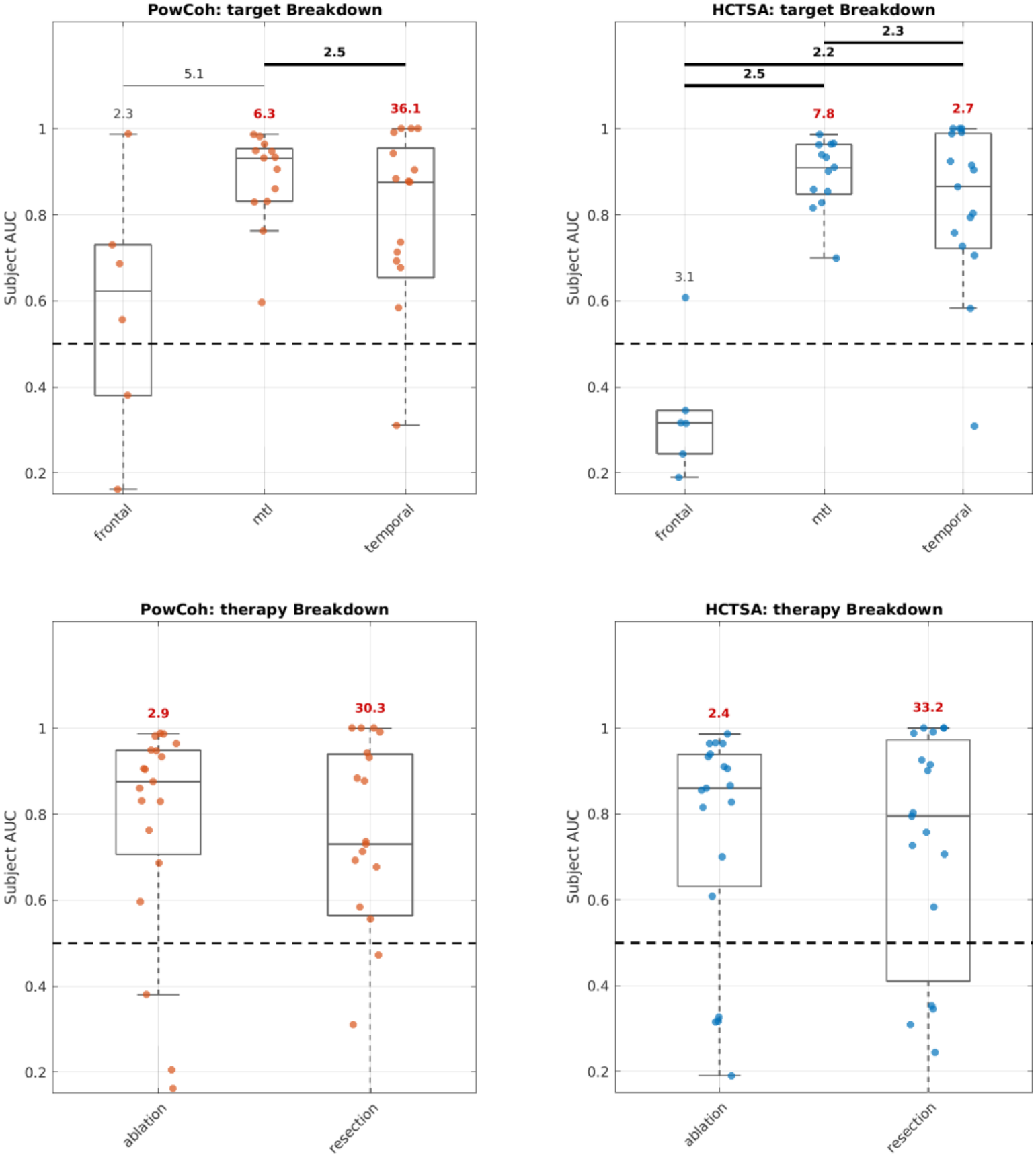
Stratified Subgroup Analyses of SOZ Localisation Performance Across Clinical and Demographic Factors. Subject-averaged Area Under the Curve (AUC) distributions for Seizure Onset Zone (SOZ) classification across clinical subgroups, comparing standard Power and Coherence metrics (PowCoh, left panels in orange) against high-dimensional time-series features (HCTSA, right panels in blue). Performance is stratified across: **(Row 1)** Surgical outcome (Failure [F] vs. Success [S]); **(Row 2)** Sub-classified Engel outcome scale (1a, 1b, 1d, 2a, 3a); **(Row 3)** Intracranial recording modality (ECoG vs. SEEG); **(Row 4)** Patient handedness (Left [L] vs. Right [R]); **(Row 5)** Pathological lesion status (Lesional vs. Non-lesional); **(Row 6)** Biological sex (Female [F] vs. Male [M]); **(Row 7)** Anatomical resection target (Frontal, Mesial Temporal Lobe [MTL], and Temporal); and **(Row 8)** Interventional therapy type (Ablation vs. Resection). Red numbers above box plots indicate Bayes Factors (*BF*_10_) quantifying the strength of evidence for above-chance performance (*AUC* > 0.5, indicated by the horizontal dashed line). Horizontal bars with black values in panel G denote pairwise Bayes Factors between anatomical regions.

**Figure S3.**
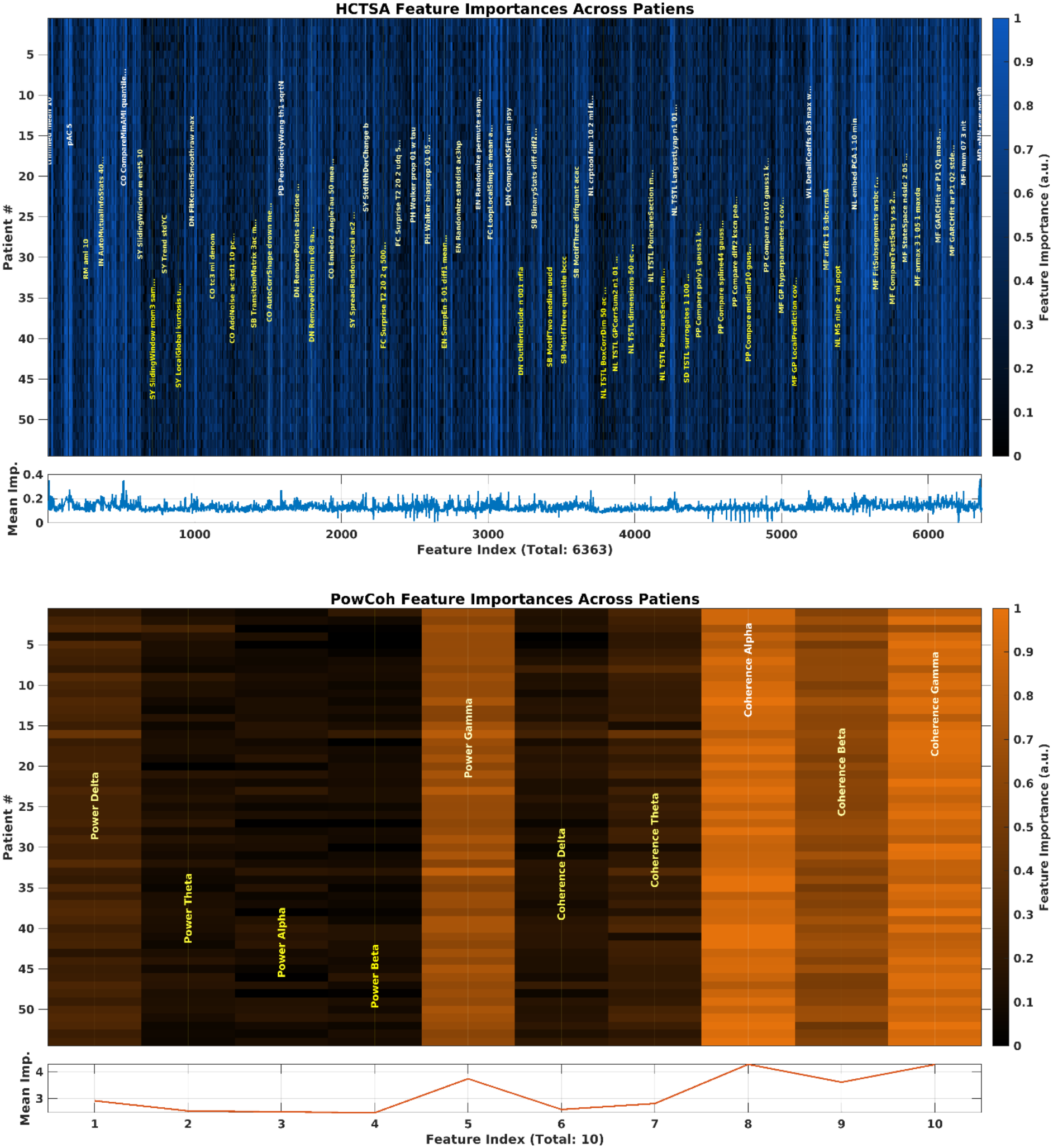
Feature Importance Consistency Across Leave-One-Patient-Out Cross-Validation Folds. Heatmaps displaying normalised Out-Of-Bag (OOB) Permuted Predictor Delta Error scores across all 55 leave-one-patient-out cross-validation folds (y-axis) for individual feature indices (x-axis). **(Top)** Feature importance stability matrix across 6,363 filtered high-dimensional HCTSA features, with top-contributing algorithms annotated in yellow/white text (e.g., MD_pNN micro-transient variants, CO_CompareMinAMI non-linear auto-mutual information, and DN_RemovePoints metrics). Below the matrix, the line plot shows the mean feature importance across all patient folds. **(Bottom)** Feature importance stability matrix across the 10 standard spectral power and functional coherence metrics (PowCoh), with mean importance across folds shown in the line plot below. Spectral coherence in Alpha and Gamma frequency bands along with Gamma power consistently drive classification across folds.

**Figure S4.**
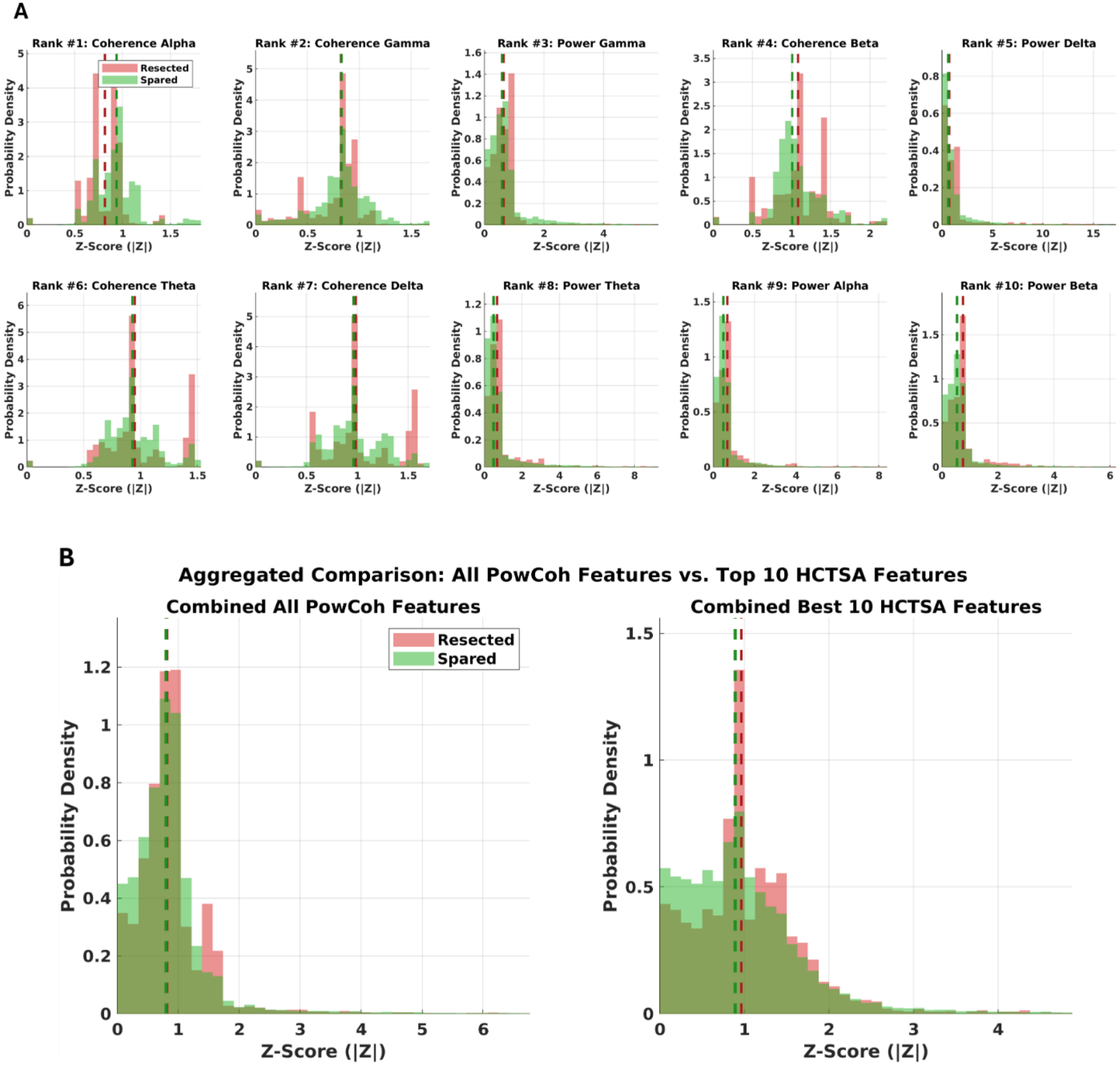
Normative abnormality Z-score distributions for conventional PowCoh features and aggregated domain comparisons. **(A)** Probability density functions of absolute normative Z-scores (|*Z*|) comparing resected (red) and spared (green) channels across the 10 individual conventional spectral power and coherence (PowCoh) features. **(B)** Aggregated probability density distributions combining all 10 PowCoh features (left) versus the top 10 HCTSA features (right), demonstrating a broader rightward tail shift and stronger separation of resected from spared contacts for HCTSA. Dashed vertical lines indicate group mean |*Z*| values.

**Figure S5.**
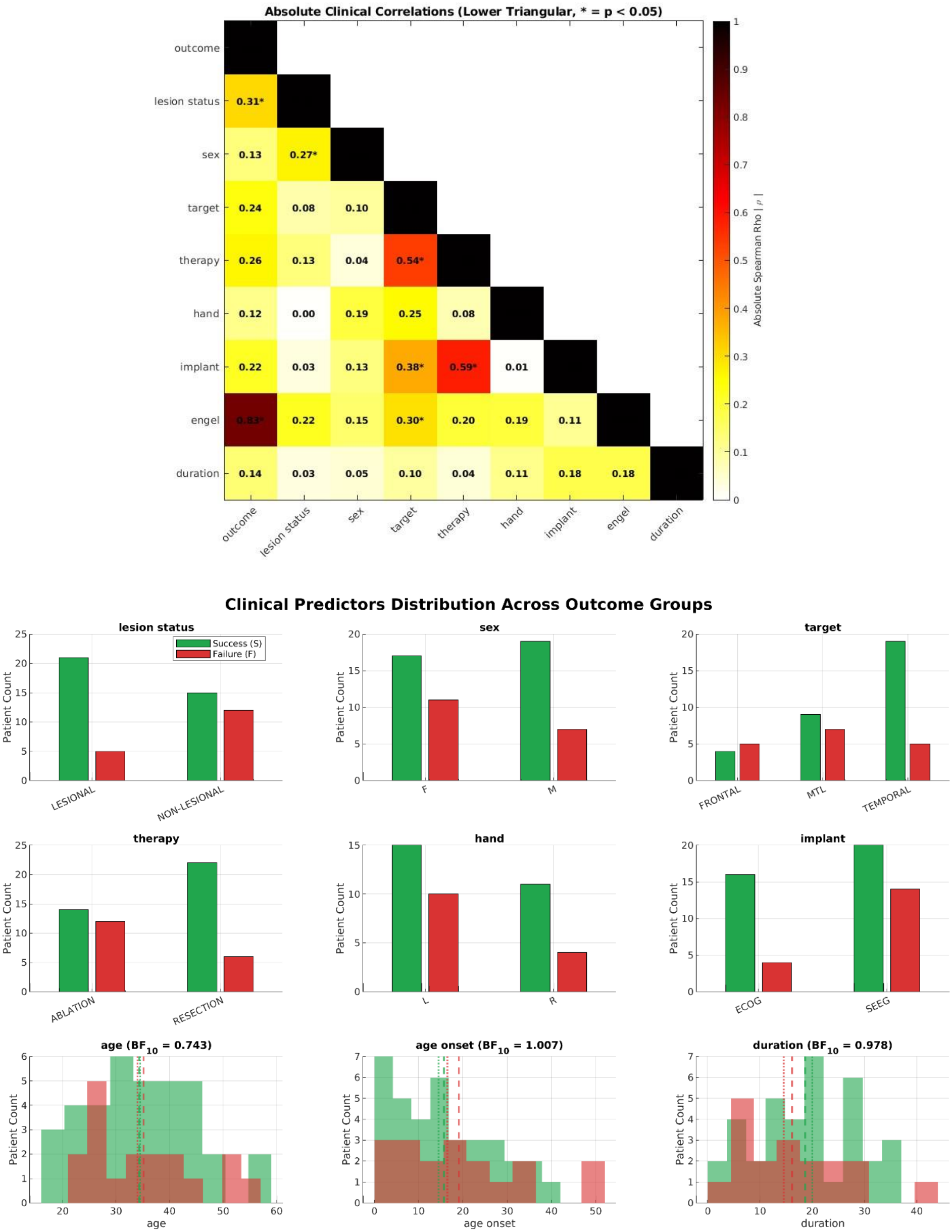
Bivariate Correlations and Distribution Profiles of Clinical Predictors Across Post-Surgical Outcome Groups. **(Top)** Lower triangular correlation matrix showing absolute Spearman rank correlation coefficients (|*ρ*|) among clinical and demographic parameters (statistically significant correlations at *p* < 0.05 are denoted by asterisks). High internal correlations exist between surgical target, interventional therapy type, and recording implant modality. **(Bottom)** Stacked bar charts and histogram distributions comparing categorical and continuous clinical variables between surgical outcome groups: Surgical Success (Engel Class I, green) vs. Surgical Failure (Engel Class II+, red). Panels depict distributions for lesion status, sex, resection target, therapy type, handedness, implant modality, patient age, age of seizure onset, and epilepsy duration. Insets for continuous metrics display Bayes Factors (*BF*_10_) from Bayesian independent-samples t-tests, indicating anecdotal or null evidence for single-variable outcome discrimination based purely on patient age (*BF*_10_ = 0.743), age at onset (*BF*_10_ = 1.007), or disease duration (*BF*_10_ = 0.978).

**Figure S6.**
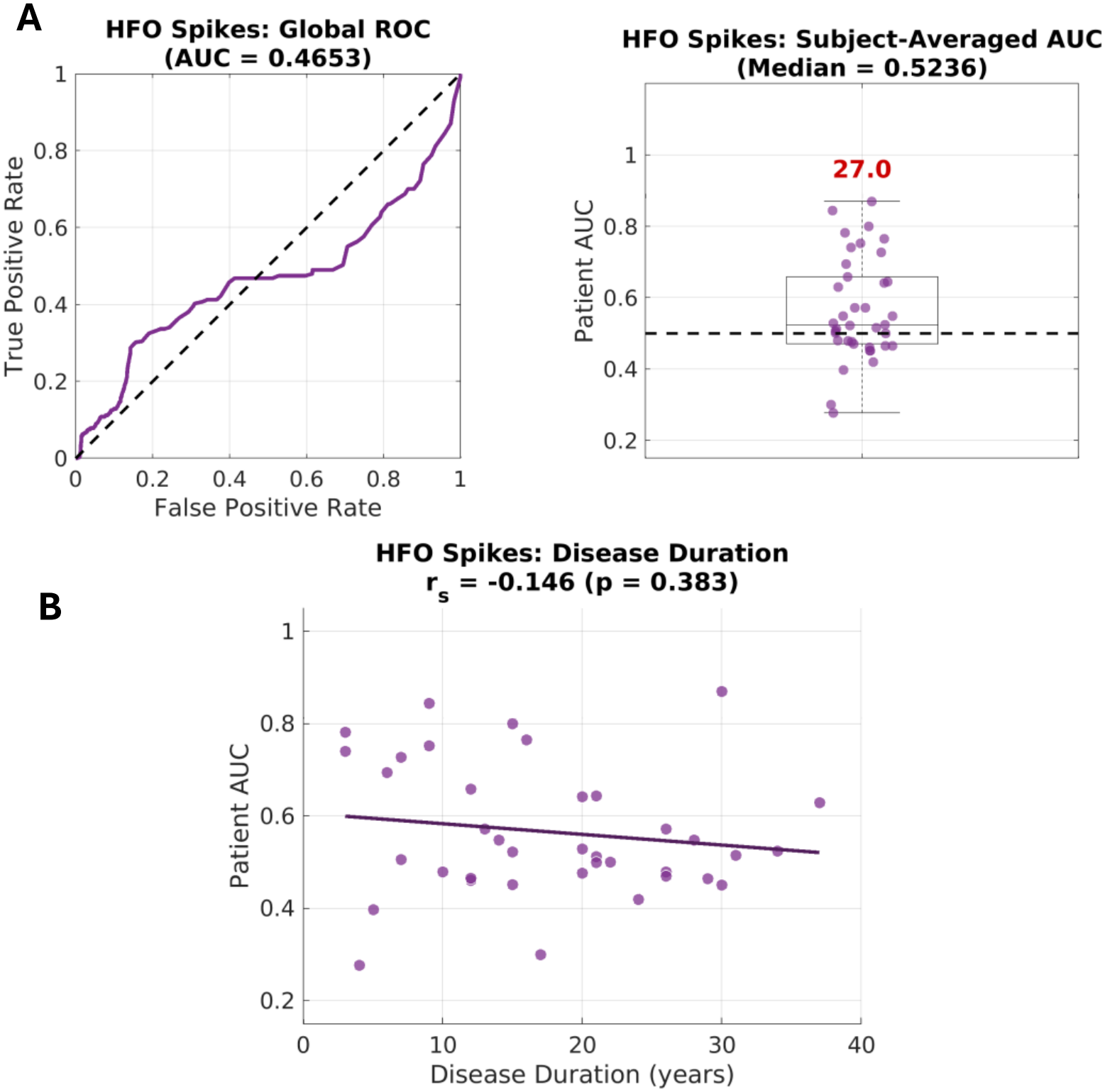
SOZ localisation performance and disease duration correlation for interictal HFO-spike rates. Co-occurring interictal HFO-spike rates (60–85 Hz bandpass filter at 200 Hz sampling rate) were evaluated across patients to benchmark against normative time-series profiling; prior work suggests co-occurring HFO-spikes can be more predictive of the SOZ than HFOs or spikes alone [Roehri et al., 2018; Shi et al., 2024; Fabbri et al., 2025; Abdallah et al., 2025]. **(A)** Receiver operating characteristic (ROC) curve (left; global AUC = 0.4653) and subject-averaged AUC distribution (right; median AUC = 0.5236) for automated interictal HFO-spike detection rates across patients, showing near-chance performance compared with PowCoh (median AUC = 0.8462) and HCTSA (median AUC = 0.8415). **(B)** Spearman rank correlation between individual subject HFO-spike localisation AUCs and disease duration in years (*r_s_* = −0.146, *p* = 0.383), showing no significant association unlike the electrophysiological feature spaces.

## Notes

### Competing Interest Statement

The authors have declared no competing interest.

